# Routine malaria surveillance in Mozambique, 2017–2025: data quality and its effect on incidence estimates

**DOI:** 10.64898/2026.12.17.26370610

**Authors:** Beatriz Arregui-Gallego, Alfa Moiane, Gerson Afai, Bernardete Rafael, Kulssum Mussa, Beatriz Galatas, Stélio Tembe, Alfredo Mayor, Arnau Pujol

**Author notes:** Corresponding author: Beatriz Arregui-Gallego. These authors jointly supervised this work (Alfredo Mayor, Arnau Pujol).

## Abstract

Routine surveillance data are the primary source used to guide malaria interventions, but how the quality of these data affects incidence estimates is rarely quantified. We retrospectively assessed the completeness and internal consistency of monthly District Health Information System (DHIS2) reports from 1,937 Mozambican health facilities, 2017–2025, and corrected them with an open-source framework co-developed with the National Malaria Control Programme. The framework removes inconsistent records, adjusts untested cases by test positivity, interpolates short reporting gaps, and reconstructs prolonged interruptions from district trends and seasonality. Both gap corrections agreed closely with withheld data. Inconsistent records and short reporting gaps declined between 2017 and 2025, mostly before 2022. Compared with the reported data, corrected national case totals were 1.12% higher and the apparent rise in incidence between 2017 and 2025 was smaller (5.4% against 6.2%). Locally, corrected incidence differed by more than 10% in 3.2% of district-years and 6.1% of facility-years, and 24 district-years moved to a higher World Health Organization incidence stratum. Prolonged interruptions clustered in conflict-affected Cabo Delgado. Of six disruptions tested, only armed conflict was associated with changes in reporting gaps. Monitoring data quality would strengthen the use of routine data to follow trends and target interventions.

## Introduction

Mozambique remains among the countries with the highest malaria burden globally, with 3.8% of the estimated 287 million malaria cases worldwide in 2025, making effective control strategies a critical public health priority [1]. National control programmes rely on routine surveillance data reported through the District Health Information System (DHIS2; Sistema de Informação de Saúde para Monitoria e Avaliação, SIS-MA) [2] to stratify transmission risk, allocate resources, and monitor intervention impact. Routine health facility data provide the continuous, geographically resolved epidemiological intelligence essential for malaria control and elimination.

Data continuity can be affected by infrastructure constraints, extreme weather events, or shifts in catchment populations driven by migration and seasonal mobility, factors whose relative contribution is rarely tested directly [3–5]. A fall in reported cases may therefore reflect interrupted reporting or services, or patients seeking care elsewhere, rather than a genuine reduction in transmission. In Mozambique, where transmission ranges from high-burden provinces in the north and centre to districts approaching elimination in the south, such distortions can misdirect resources and mislead the interpretation of trends.

Model-based burden estimation methods, including geostatistical frameworks that integrate household survey prevalence data with environmental covariates, largely bypass facility-based surveillance, treating it as too unreliable to anchor estimates [6, 7]. The World Health Organization (WHO) likewise derives case estimates for Mozambique from modelled parasite prevalence [1]. While powerful for generating national and continental burden maps, these approaches sacrifice the temporal resolution, age disaggregation, and facility-level granularity that programme managers require for operational decision-making [8].

Routine DHIS2 data are often analysed without a systematic quality-correction step, even though completeness, logical consistency and continuity vary across settings and over time [8–12]. Single-imputation strategies such as last-observation-carried-forward or mean substitution bias estimates and understate uncertainty [13, 14], and cannot reproduce seasonal peaks or distinguish a structural interruption from a transient omission.

Model-based approaches to recover missing routine malaria data have been developed, including space–time geostatistical prediction of missing facility reports [15] and facility-level imputation of missing monthly values [9], but treat missing data as a single category. To our knowledge, no open-source framework distinguishes between types of reporting failure (facility non-operation, extended structural interruptions and short anomalous zeros) and treats each according to its probable cause at national scale, with each gap correction validated against withheld observed data, while preserving the operational interpretability required for programmatic use.

In this study, we extend established adjustments of routine malaria data for incomplete testing and reporting [16, 17] into a multi-stage framework, co-developed with the Mozambican National Malaria Control Programme (NMCP), that treats each type of reporting failure separately at facility-month level. We aimed to: (i) characterise the scale and spatial distribution of reporting disruptions across Mozambique and test which circumstances explain them; (ii) estimate how each correction stage changes national trends and district-level burden estimates, including transmission stratification; and (iii) validate the reconstruction through cross-validation.

## Results

### Overview of the Correction

We corrected monthly malaria reports from health facilities in Mozambique, January 2017 to December 2025, separately for each facility, month and age group. Cleaned cases were confirmed plus clinical cases after removing inconsistent records. Stage 1 (N1) adjusted untested cases by the test positivity of the same facility, month and age group. Stage 2 (N2) tested whether runs of one to three months with no malaria data reported were plausible and interpolated those that were not. Stage 3 (N3) reconstructed structural gaps, runs of four or more such months, from the facility’s own level and the trend and seasonal pattern of its district. Structural gaps were left unfilled when the facility had a short reporting history or fewer than three other facilities in its district reported throughout the gap year (Methods).

### Data Completeness, Facility Retention and Population Denominators

From the initial 2,323 health facilities in the DHIS2 database, 1,937 (83.4%) were retained after removing facilities in which confirmed cases (C), clinical cases not confirmed by a parasitological test (NC), individuals tested (TE) and treatments administered (TR) were zero throughout the study period. Geographic coordinates were available for 1,708 facilities (88.2%). Official catchment population data were unavailable for 171 facilities (8.8%). Of these, 93 had valid GPS coordinates and were assigned Voronoi-derived denominators, while 78 had neither and could not be given a facility-level denominator. Their cases are nevertheless included in district, provincial, and national totals.

Voronoi-derived denominators correlated strongly with official NMCP figures (Spearman’s ρ = 0.794 over 6,406 facility-years with an official figure), but facility-level errors were substantial (national median 33.1%, 26.2–41.2% across provinces). Facility-level incidence based on them should therefore be interpreted with caution. Nationally, 3.35% of N3 cases occurred in facilities with a Voronoi-estimated denominator, rising to 48.7% in the most affected district. This limitation is confined to facility-level incidence: district, provincial, and national incidence use projections of the Instituto Nacional de Estatística (INE), and comparisons between correction stages use the same denominator at every stage.

### Classification of Facility-Month Observations

A total of 208,512 facility-month observations were evaluated across the study period and classified by operational status. Of these, 23,486 under-5 and 22,689 ≥5 records (11.3% and 10.9%) fell in zero-reporting periods at the start or end of a facility’s series and were excluded from imputation as temporal non-operation.

In gaps of fewer than four months, the plausibility test evaluated 6,282 facility–month–age-group records (6,230 zero-reporting months and 52 months without tests but with other recorded values). It retained 652 of 3,155 under-5 records (20.7%) and 179 of 3,127 ≥5 records (5.7%) as genuine epidemiological absences; the rest were imputed by linear interpolation. Alternative distributions and expected counts changed the cases added by N2 by at most 0.11% (Supplementary Note 1).

Internal structural gaps (four or more consecutive months) covered 3,581 facility–month–age-group observations (1,916 under-5 and 1,665 ≥5), of which 1,283 (35.8%) were reconstructed by N3 (Supplementary Table 1; Supplementary Fig. 1). Most of the remainder (1,619; 45.2%) came from 60 Cabo Delgado gaps that overlapped months of whole-district silence. The other 679 (19.0%) did not meet the eligibility rules. Overall, 2,235 of these 3,581 observations (62%) were in Cabo Delgado.

### Temporal and Provincial Patterns in Reporting

Four data-quality metrics improved significantly between 2017 and 2025 (linear trend of each metric on its annual values; Fig. 1). Treatment exceeding recorded diagnoses fell from 12.6% of facility-months to 2.6% (p < 0.001), treatments without recorded cases from 0.3% to 0.1% (p = 0.002), confirmed cases exceeding those tested (C > TE) from 2.4% to below 0.1% (p < 0.001), and short anomalous zeros corrected in Stage 2 from 3.8% to 0.7% (p < 0.001). Almost all of this improvement occurred by 2022, after which the four metrics fluctuated at low levels. Structural gaps, in contrast, showed no linear trend (reconstructed by N3, p = 0.34; left unfilled, p = 0.24), but rose in 2020–2021.

**Fig. 1.**
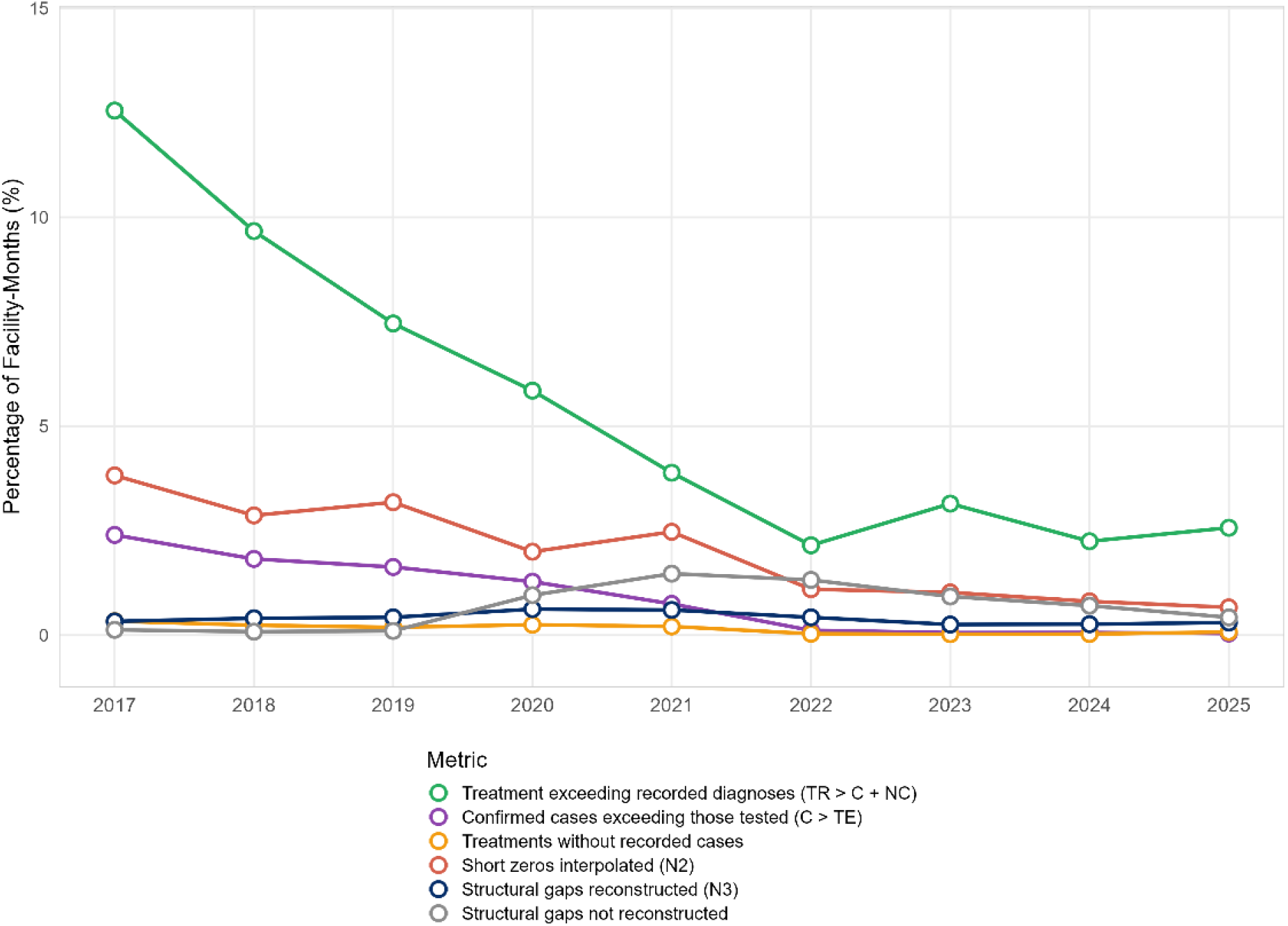
Annual trends in data-quality metrics and corrections, 2017–2025, as percentages of all facility-months in the year. Green: treatment exceeding recorded diagnoses (TR > C + NC); orange: treatments without recorded cases; purple: confirmed cases exceeding those tested (C > TE); salmon-red: short anomalous zeros interpolated (N2); dark blue: structural gaps reconstructed (N3); grey: structural gaps not reconstructed.

Corrections were unevenly distributed across provinces (Fig. 2). Cabo Delgado had the highest share of facility-months requiring correction (11.7%); 3.0 percentage points were short gaps interpolated, 1.5 were structural gaps reconstructed by N3 and 7.2 were structural gaps that could not be reconstructed. Maputo City, Maputo Province and Niassa followed at 3.9–4.9%. In the remaining seven provinces corrections affected 1.2–2.9% of facility-months, mostly short-gap interpolations.

**Fig. 2.**
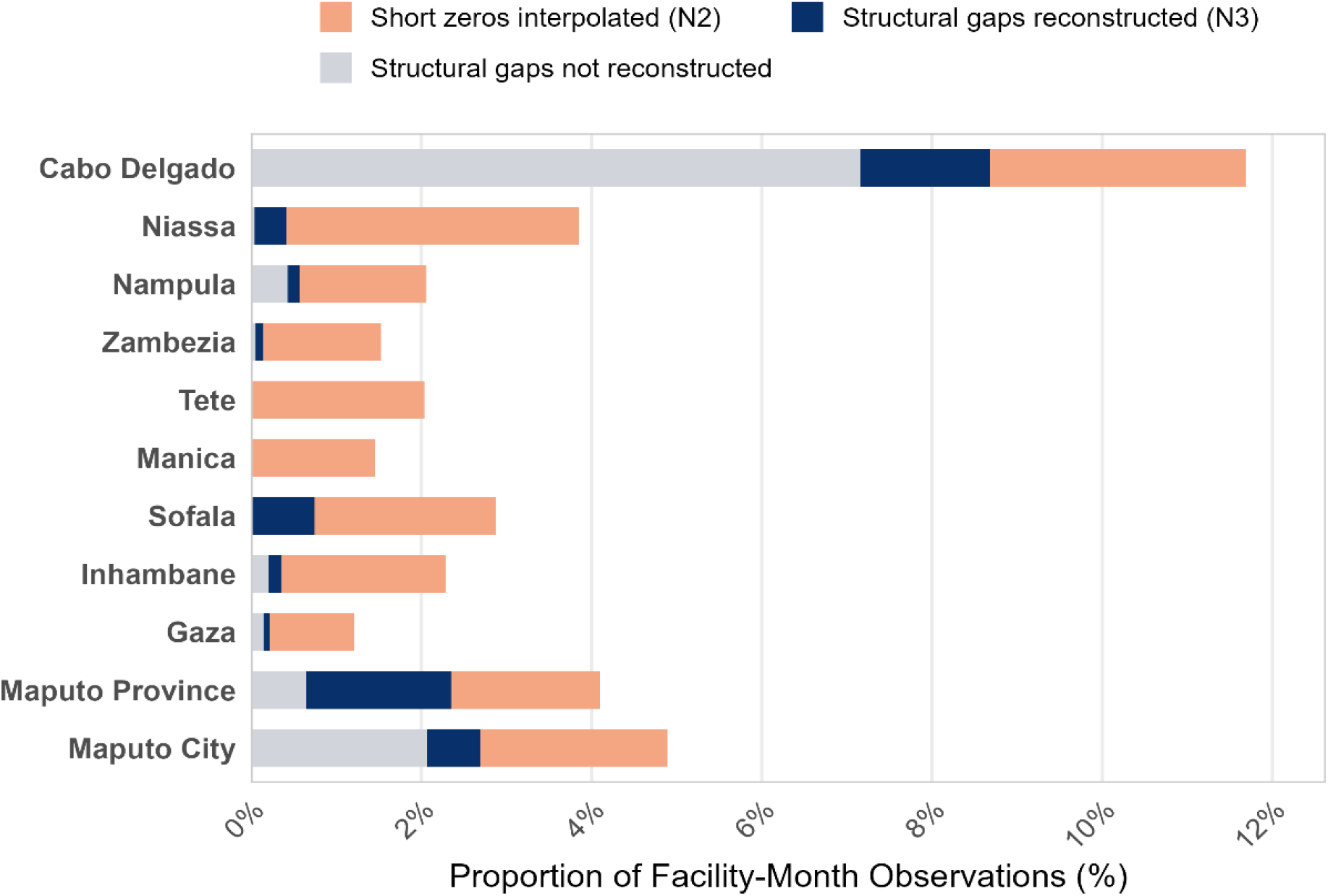
Facility-months requiring correction, by type and province, 2017–2025 combined. Provinces ordered from north to south. Salmon: short anomalous zeros interpolated (N2); dark blue: structural gaps reconstructed (N3); light grey: structural gaps not reconstructed.

Over time (Supplementary Fig. 2), structural gaps in Cabo Delgado peaked in 2021 and remained high in 2022. In Maputo City they also peaked in 2021, at about 6% of facility-months, and rose again to about 5% in 2025. Of its 149 structural gap-months, 112 (75.2%) could not be reconstructed, mostly for lack of complete reporting in the district or in the facility itself.

### Cumulative Impact of the Correction Stages on National Burden Estimates

Data cleaning changed case counts in two ways before correction. The 1,753 facility–month–age-group records with more confirmed cases than tests (C > TE), holding 752,868 confirmed cases (0.7% of all reported) and 2,317 clinical cases, were set to zero (see Methods). N2 interpolated 94% of these records; keeping them as reported (with TE set equal to C) would have raised the corrected total by 0.20% and changed the 2017–2025 increase in corrected cases from 29.0% to 28.1%. Limiting treatments to TE + NC in 1,320 records reduced N1 by 268,634 cases (0.26%), 75% of them in 2017–2018.

The three subsequent correction stages added distinct increments to the national total (Fig. 3a). N1 added 329,595 cases (+0.32% over the cleaned data), distributed across all provinces and years, and was the only stage that lowered incidence in some district-years. N2 added a further 1,394,598 (+1.37% of the cleaned total; 39% of them in months set to zero by the C > TE rule), also spread across the country. N3 added 176,265 (+0.17% of the cleaned total), concentrated in a few districts (Fig. 4): ten districts accounted for 76% of these cases, led by Nhamatanda (Sofala), Nangade (Cabo Delgado) and Nampula Cidade (Nampula). In total, correction recovered 1,900,457 cases, a 1.86% increase over the cleaned data (stage increments rounded separately). Against reported cases, which include the 755,185 cases set to zero by the C > TE rule, the net increase was 1,145,272 cases (1.12%).

**Fig. 3.**
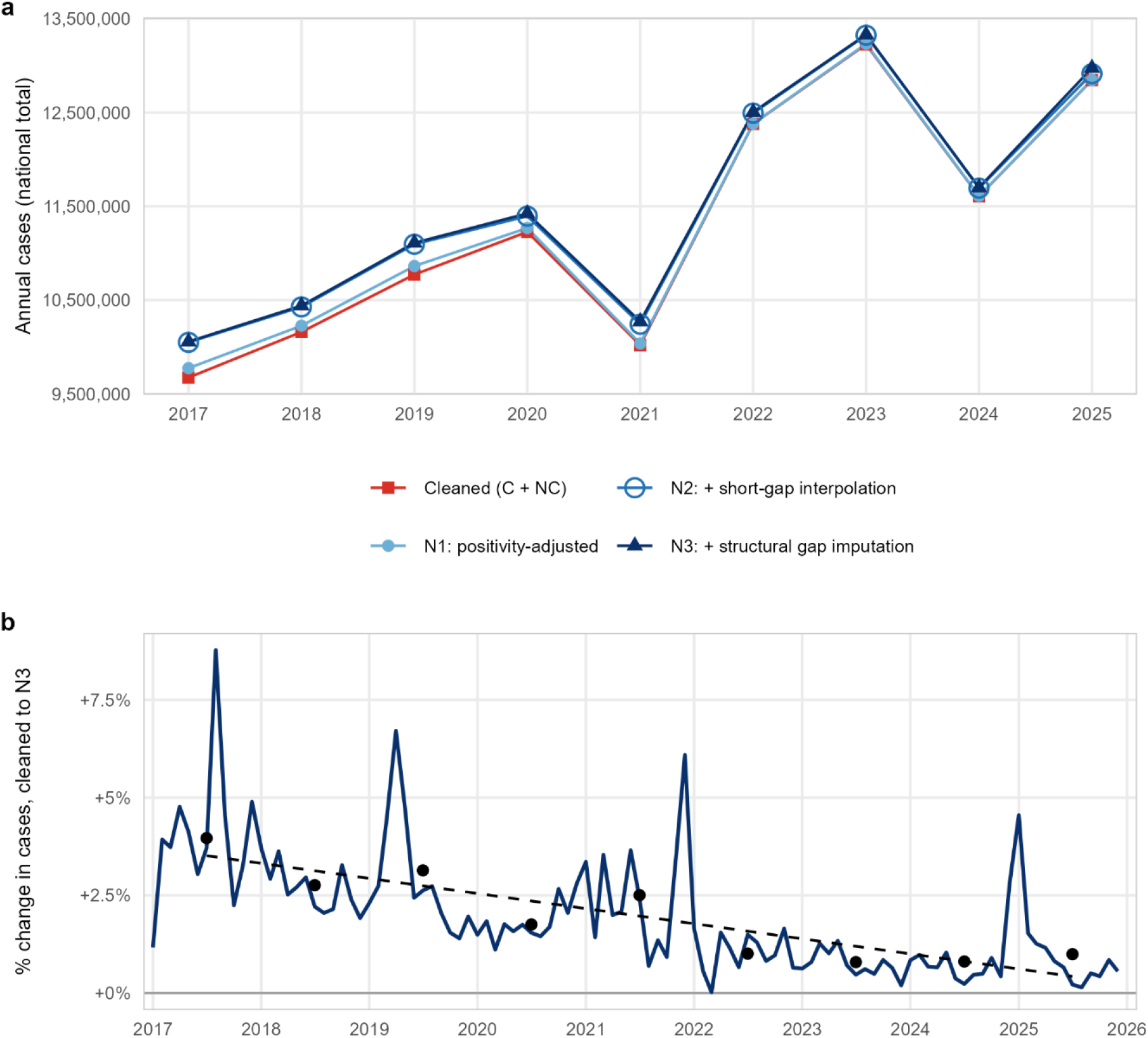
National correction by stage, 2017–2025. (a) National annual malaria case totals at each correction stage. Red: cleaned cases (C + NC); light blue: N1 (positivity-adjusted); mid blue: N2 (N1 + short-gap interpolation); dark blue: N3 (N2 + structural gap imputation). Each line is a cumulative national total, so the vertical distance between adjacent lines is the incremental recovery attributable to that stage. (b) Monthly percentage difference between the corrected (N3) and the cleaned national case count (line), with the annual values (points) and the linear trend fitted to them (dashed line).

**Fig. 4.**
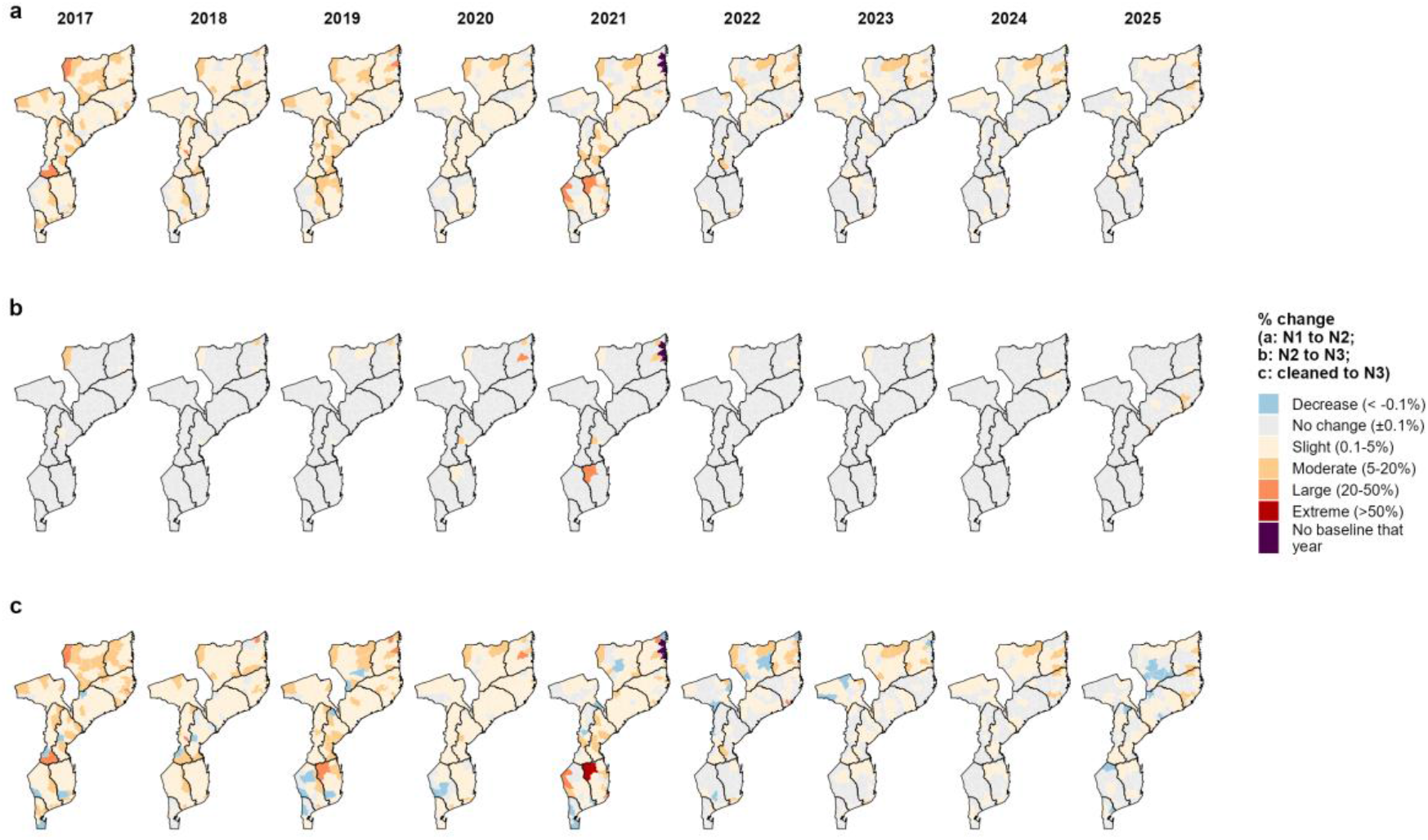
District-level corrections by year, 2017–2025. (a) Cases added by short-gap interpolation, as a percentage of the N1 total (N1 to N2). (b) Cases added by structural gap imputation, as a percentage of the N2 total (N2 to N3). (c) Total percentage change in annual incidence from the cleaned to the corrected (N3) series. All panels share the same classes; light blue marks decreases, and purple marks district-years with no baseline (including district-years with no report at all, which are not reconstructed), for which the percentage is undefined. Maputo City’s seven urban districts are shown as one district.

The correction declined over time (Fig. 3b). Despite year-to-year oscillation, including a transient rise to +2.50% in 2021, it fell by 0.39 percentage points per year on average (linear regression on annual values, 95% CI 0.22–0.55, p < 0.001, R² = 0.82), from +3.96% in 2017 to +0.99% in 2025. As the correction was larger in the earlier years, the rise in incidence was smaller in the corrected series. National incidence increased from 355.1 to 377.1 cases per 1,000 between 2017 and 2025 in the reported data (+6.2%), from 347.2 to 376.8 in the cleaned series (+8.5%) and from 360.9 to 380.6 in the corrected series (+5.4%) (Supplementary Table 2). None of the three series showed a statistically significant linear trend over the nine years (p ≥ 0.32).

The correction peaked sharply in August 2017 (+8.8%), April 2019 (+6.7%), December 2021 (+6.1%) and January 2025 (+4.6%) (Fig, 3b). All coincided with unusually many zero-reporting records (84–200, against 38–53 in the same month of other years), and more than 90% of the extra correction in these months came from short-gap interpolation (N2). They were concentrated in Sofala (August 2017), Cabo Delgado and Sofala after cyclones Kenneth and Idai (April 2019), Sofala and Inhambane (December 2021), and Nampula during the post-electoral unrest and after Cyclone Dikeledi (January 2025).

### Spatial Distribution of the Corrections

Over the full period, the correction varied widely across provinces (Supplementary Figs. 3 and 4), from +3.53% in Cabo Delgado to +0.10% in Maputo City. Cabo Delgado accounted for 18.7% of all cases recovered nationally while contributing 9.9% of cleaned cases. In several months, mostly between late 2021 and 2023, correction raised its monthly cases by more than 10% over the cleaned cases, and by more than 25% in early 2019. At finer scales the correction was larger. Incidence changed by more than 10% in 62 of 1,446 district-years (4.3%) and in 1,143 of 15,620 facility-years (7.3%), and by more than 25% in 287 facility-years (1.8%). Against the reported data, 46 district-years (3.2%) and 953 facility-years (6.1%) changed by more than 10%.

The corrections have markedly different spatial patterns (Fig. 4). The N1 to N2 correction (Fig. 4a) was diffuse. In most district-years it added less than 5% of cases, larger corrections were scattered across provinces rather than clustered, and the share of districts requiring any correction declined from 2022. The N2 to N3 correction (Fig. 4b) was concentrated in a few districts. Recovery clustered in northern Cabo Delgado (Nangade and Meluco), mainly in 2018–2021. From 2022, most structural gaps in this area were left unfilled because the district lacked three facilities reporting every month. In the coastal districts most affected by the conflict (Mocimboa da Praia, Muidumbe, Quissanga, Palma and Macomia), these included months in which no facility in the district reported. Smaller signals appear in Maputo Province and Niassa in 2017–2018, in Sofala in 2020–2021, and in Nampula and Zambezia in 2025. The largest single increases were in Mabote (Inhambane) in 2021 (+33.0%) and Luabo (Zambezia) in 2025 (+26.8%). The total correction from cleaned cases to N3 (Fig. 4c) follows the same pattern, exceeding 20% only in scattered district-years, mostly before 2022. Annual incidence at each correction stage is mapped in Supplementary Fig. 5.

Applying the WHO incidence strata (see Methods), 32 of the 1,446 district-years (2.2%), in 29 of 161 districts, were placed in a higher stratum after correction than in the cleaned series, and none in a lower one (Supplementary Tables 2 and 3). In 25 of these 32 district-years, cleaned incidence was already within 10% of the threshold crossed, including eight that were above it in the reported data and fell just below it after cleaning. The other 24 (1.7%) also moved to a higher stratum against reported cases, 17 of them within 10% of the threshold. Thirty-one of the 32 occurred before 2022.

### Disruptions Associated with Reporting Gaps

Of the six candidate disruptions tested (armed conflict in Cabo Delgado, tropical cyclones, post-electoral unrest, mass malaria campaigns, the onset of COVID-19 and health worker strikes), only armed conflict was associated with a significant change in reporting gaps (Supplementary Table 4). Between March and August 2020, the period of escalation documented in published conflict reports [18, 19], the share of facility-months in structural gaps in the seven core conflict districts rose by 54.8 percentage points more than in the rest of the country (p < 0.001). All seven crossed a 25% reporting-gap threshold in 2020. The only other Cabo Delgado district to do so, Ibo, was also attacked by insurgents that year [20]. Metuge, which received rather than lost displaced populations, had no structural gaps at any point, consistent with a conflict-related disruption rather than a province-wide reporting artefact.

No effect was found for tropical cyclones (eleven storms; smallest p = 0.052, for Cyclone Jude), post-electoral unrest (adjusted p = 0.72), mass malaria campaigns (twelve campaigns pooled; p = 0.35), the onset of COVID-19 (adjusted p = 0.066) or health worker strikes (adjusted p = 0.56). Outside Cabo Delgado, structural gaps were unusually frequent in January–April 2025 (Supplementary Note 2), although small in absolute terms: 26–33 facility–month–age-group records per month, against 5–7 in the same months of other years. More than half of this excess came from five districts: Moma, Mogovolas and Erati (Nampula), Luabo (Zambezia) and KaMavota (Maputo City).

### Validation and Anomaly Screening

Reconstructed values agreed closely with the withheld data (Table 1). Short-gap interpolation reached a Spearman’s ρ of 0.936 (95% CI 0.926–0.944) with an aggregate bias of +1.09% (95% CI −1.99 to +4.28), consistently across gap lengths, seasons and provinces. Structural gap imputation reached ρ = 0.903 for 4-month gaps and 0.900 for 6-month gaps, with aggregate biases of −0.6% (95% CI −2.4 to +1.2) and +0.3% (95% CI −1.4 to +2.0). Agreement for individual months was more limited, with 42–53% of estimates within ±25% of the true value. The seasonal reconstruction recovered withheld values with higher rank correlation than carry-forward or mean substitution at every gap length from two months, and a rank correlation similar to that of linear interpolation for gaps of four to six months (0.888– 0.907 versus 0.873–0.895), with similar absolute errors (Supplementary Table 5).

**Table 1.** Cross-validation performance by simulated gap length: short-gap interpolation (N2) and structural gap imputation (N3). N obs.: facility-months scored; Mean true: mean monthly cases per facility in the validation sample; MAE: mean absolute error; RMSE: root mean square error (cases/month); MAE (% mean) = MAE / mean true × 100; Bias = (Σ estimated − Σ true) / Σ true × 100; Within ±10% or ±25%: share of gap-months with |estimated − true| / (true + 1) ≤ 10% or 25%. 95% CIs from 2,000 bootstrap replicates over facilities, stratified by province. The two age groups are scored combined. N2: 30% random sample per province of facilities with >95% completeness (545 facilities; 540–541 had enough observed months for each gap length), gaps placed over observed months only. N3: 20% random sample per province of facilities with >95% completeness over their period of operation and ≥24 valid months (349 facilities), ten interior gaps of each length per facility in different positions, scored together; only gap-months with a reported value in both age groups, both reconstructed by N3, are scored, and 79 four-month and 92 six-month gaps (2.3% and 2.6%) that the method’s eligibility rules could not reconstruct are excluded. Across the ten placements, ρ ranged from 0.881 to 0.921 (4 months) and 0.889 to 0.917 (6 months), and bias from −3.9% to +3.6% and −2.3% to +4.5%.

| **Gap (months)** | **N obs.** | **Mean true** | **Spearman ρ (95% CI)** | **MAE** | **MAE (% mean)** | **RMSE** | **Bias % (95% CI)** | **Within ±10%** | **Within ±25%** |
|---|---|---|---|---|---|---|---|---|---|
| **Short-gap interpolation (N2)** |  |  |  |  |  |  |  |  |  |
| 1 | 541 | 531.5 | 0.944 (0.929–0.955) | 139.4 | 26.2% | 274.0 | +1.05 (−2.89 to +5.52) | 23.1% | 52.9% |
| 2 | 1,082 | 561.3 | 0.940 (0.928–0.951) | 168.2 | 29.9% | 389.6 | −3.67 (−8.25 to +1.27) | 22.3% | 48.5% |
| 3 | 1,620 | 550.0 | 0.932 (0.918–0.942) | 183.2 | 33.3% | 374.7 | +4.34 (−0.23 to +9.25) | 18.4% | 44.2% |
| Global | 3,243 | 550.7 | 0.936 (0.926–0.944) | 170.9 | 31.0% | 365.1 | +1.09 (−1.99 to +4.28) | 20.5% | 47.1% |
| **Structural gap imputation (N3)** |  |  |  |  |  |  |  |  |  |
| 4 | 13,590 | 512.3 | 0.903 (0.889–0.914) | 159.4 | 31.1% | 313.1 | −0.6 (−2.4 to +1.2) | 18.1% | 42.6% |
| 6 | 20,286 | 511.5 | 0.900 (0.886–0.912) | 162.5 | 31.8% | 318.1 | +0.3 (−1.4 to +2.0) | 17.9% | 42.5% |

National reporting completeness was 98.2% over 2017–2025 (96.7–99.0% by year). The standard completeness adjustment agreed with N3 nationally (1.2% difference) but differed by more than 10% in 48 district-years, 39 of them in Cabo Delgado (Supplementary Table 6). Outpatient consultations were recorded in 99.3% of months with malaria data and in 53.5% of the short zeros retained as genuine absences. They were recorded in only 6.9% of interpolated months and 4.2% of structural gap-months (0.1% during whole-district silence), so the months treated as missing were almost all months without a submitted form. Of 357,077 reported N1 values screened, 3,892 (1.1%) were flagged as anomalously high. Of these, 2,598 (66.8%) were corroborated by the district or the other age group. The 167 suggestive of recording errors accounted for 0.03% of national N1 (Supplementary Table 7; Supplementary Fig. 6).

## Discussion

Correcting the data changed the national malaria case total in Mozambique by 1.12% against reported cases over 2017–2025. Removing inconsistent records subtracted 755,185 cases, and the three correction stages added 1,900,457. Most districts needed no structural reconstruction at any point in the nine years, meaning uncorrected national totals are close to the corrected series. The cases added are a lower bound, as 64% of structural gap-months were left unfilled and periods before a facility opened or after it closed were not imputed. The change was larger at local level, where corrected incidence differed from the reported data by more than 10% in 6.1% of facility-years, the level at which facilities are supervised and supplied.

Reporting also improved over the study period, consistent with the strengthening of routine surveillance by the National Malaria Control Programme, and short gaps became markedly less frequent from 2022, nationally and in most provinces (Fig. 1; Supplementary Fig. 2). As a result, correction reduced the apparent rise in health-system incidence between 2017 and 2025 from 6.2% in the reported data to 5.4%, suggesting that part of this rise may reflect improved reporting rather than a change in transmission.

Prolonged reporting interruptions were concentrated in northern Cabo Delgado and coincide in timing and location with the insurgency [21], which displaced populations and interrupted services. The decline of these gaps in Fig. 4b is partly apparent, as from 2022 most of them could not be reconstructed and were left unfilled. Of the disruptions tested, only armed conflict was associated with a change in reporting gaps, which shows that the test detects a large, prolonged disruption. The other events showed no significant change, and with every window moved one year earlier the test found no more effects than expected by chance (Supplementary Table 4).

Campaigns could plausibly either divert staff from routine reporting or strengthen supervision and data review, but neither effect was detected. Routine reporting therefore appears largely resilient to isolated acute shocks. However, these tests had limited power, as each event affected few districts, and brief lapses are hard to distinguish from the short gaps that occur routinely. The only unusual rise in structural gaps outside Cabo Delgado, in early 2025, was small and fell mainly in Nampula and Zambezia, where the post-electoral unrest and cyclones Dikeledi and Jude overlapped. Their combined effect may have gone undetected given that each event was tested separately. Isolated acute shocks appear not to cause prolonged reporting interruptions, unlike armed conflict, during which facilities close for months.

The main contribution of the correction is therefore not the number of cases added, but identifying where, when and by how much inconsistent records, untested cases and reporting gaps alter local estimates, and which of them is responsible. Trend estimation, seasonality decomposition, and models relating transmission to climate or intervention coverage assume continuous time series. The corrected series make these analyses possible in most districts where gaps in the reported data would otherwise prevent them. They can also inform district stratification and resource allocation, particularly where corrections are substantial and incidence lies near a stratum threshold, as occurred mainly in the earlier years of the series.

The framework occupies an intermediate position between model-based burden estimation and uncorrected routine data. Model-based approaches anchored in household survey prevalence provide nationally representative estimates with calibrated uncertainty but largely discard facility-level temporal signals [6, 7]. The framework instead preserves the facility-level, monthly, age-disaggregated structure that programme managers use. Compared with model-based space–time imputation [15], it gives up formal uncertainty quantification in exchange for a tool that national data managers can audit and run on standard software. It outperformed carry-forward and mean substitution [13, 14] and, for gaps of four to six months, matched linear interpolation in rank correlation while following the seasonal pattern within the gap. The standard adjustment for reporting completeness gave similar national totals but diverged in conflict-affected districts of Cabo Delgado, where it probably overestimates burden by counting cases for facilities that had closed.

Health-system counts in 2025 exceeded WHO’s estimate for Mozambique: 12.9 million cases were reported and 13.0 million remained after correction, against an estimated 11 million [1]. WHO derives this estimate from modelled parasite prevalence rather than from routine data [1], so the two are not directly comparable, but the excess deserves attention, because community burden should exceed facility-based counts where access to care is limited. Routine counts may exceed the number of new infections when patients return during the same episode, when a case is recorded both by a community health worker and at a facility, or when rapid tests based on histidine-rich protein 2 remain positive for weeks after a treated infection [22]. The present framework corrects only for missing and logically inconsistent reports, not for such over-counting.

The two correction stages also yield indicators that could be monitored routinely at district level. The proportion of facility-months requiring short-gap interpolation reflects reporting practice and may help to prioritise supervision and training, whereas the proportion within structural gaps reflects continuity of service delivery. Both could be tracked in the annual DHIS2 data-quality review alongside the standard reporting rate and timeliness, together with the list of anomalous values flagged for verification against facility registers. Sharp increases in structural gaps may signal service interruption and could prompt verification with provincial teams and, where needed, outreach services and the redistribution of commodities towards areas receiving displaced populations. Periods in which entire districts stopped reporting should be interpreted alongside displacement data rather than as an absence of malaria. Distinguishing such non-reporting from service closure would be easier if national facility registers recorded opening, closure, relocation, and renaming dates, which would also strengthen facility-level incidence estimation.

The main strength of the framework is its validated, reproducible and open-source implementation, which requires only routine DHIS2 data, the NMCP’s facility catchment populations, census projections and publicly available population rasters. Each gap correction was validated against withheld observed data and independently checked against outpatient consultations, and the contribution of each stage to the totals is reported separately (Fig. 3a), so the effect of every adjustment can be traced.

Several limitations should be acknowledged. The correction addresses only incomplete testing and reporting within the facilities that report to DHIS2, mostly public, so estimates represent health-system rather than community incidence. Where access is reduced, community burden will exceed facility-based estimates, and patient movement between catchments may duplicate or fragment episodes in ways that aggregate DHIS2 data cannot resolve. Runs of four or more zero-reporting months were treated as structural gaps without a plausibility test, so some may reflect a genuine absence of patients, in low-transmission settings or during temporary closures, rather than missing reports. The eligibility thresholds for structural gap imputation were deliberately conservative so that genuinely unknown periods were not estimated speculatively, at the cost of leaving burden unobserved in the most disrupted districts. District-informed ratio scaling assumes that reporting facilities are representative of non-reporting ones and that facilities share their district’s interventions, which may not hold for sub-district trials. Cross-validation was necessarily performed on the most complete facilities, so its accuracy may be lower for facilities with short reporting histories. Population denominators are of mixed provenance (official catchment figures, Voronoi estimates, and census projections at district level), and incidence comparisons should be interpreted accordingly. Finally, the error of each stage was not propagated to the reconstructed totals, which are reported as point estimates to keep the results simple to interpret and use at programme level.

Correcting nine years of Mozambique’s routine malaria data changed the national case total only marginally. Data quality improved markedly until 2022, consistent with the strengthening of routine surveillance by the National Malaria Control Programme, and part of the apparent increase in health-system incidence between 2017 and 2025 may reflect this improvement rather than changes in transmission. The effect of correction was greater in districts and facilities than nationally. Prolonged reporting interruptions were infrequent, peaked in 2021 and were concentrated in conflict-affected districts of Cabo Delgado. Most could not be reconstructed, causing malaria burden during the insurgency remains partly unobserved. Correcting inconsistent records and reporting gaps, and monitoring them as indicators of reporting practice and service continuity, would strengthen the use of routine data to follow malaria trends and target interventions at district level.

## Methods

### Study Setting and Data Source

We used aggregated, non-identifiable, monthly health-facility malaria surveillance data from Mozambique for the period January 2017 to December 2025, provided by the NMCP. Data were extracted in February 2026. The two months of 2026 it contained (January and February) were excluded from all reported estimates, but were used to determine whether facilities were still operating at the end of 2025. The dataset included monthly counts, by age group (under-5 and ≥5 years), of confirmed cases (C), clinical cases not confirmed by a parasitological test (NC), individuals tested (TE), treatments administered (TR) and all-cause outpatient consultations for all 11 provinces, including those recorded by community health workers.

Population data came from the NMCP facility catchment registers, the official population projections of the Instituto Nacional de Estatística (INE) for 2017–2050 [23] and WorldPop rasters [24] (see Population Denominators and Incidence).

All computations were performed independently for each health facility, month, and age group before aggregation to district and provincial levels. The full pipeline code is publicly available at https://github.com/beatriz-arregui/dhis2-malaria-correction.

### Data Cleaning and Logical Consistency Checks

Duplicate records and facilities with no reported C, NC, TE or TR over the entire study period were removed. Month-records in which confirmed cases exceeded the number of individuals tested (C > TE) were considered implausible and all their variables were set to zero. These months were then treated as zero-reporting months in Stage 2, entering both gap detection and the plausibility test. Keeping these records instead, on the assumption that tests rather than confirmed cases were under-recorded (for example, tests performed by community health workers), is reported as a sensitivity analysis. Where treatments exceeded the number of patients tested plus clinical cases (TR > TE + NC), the treatment count used in the N1 step was limited to TE + NC. Cleaned cases, the reference for all comparisons unless stated otherwise, were confirmed plus clinical cases (C + NC) after these cleaning steps. Reported cases were C + NC, as recorded in DHIS2.

### Three-Stage Correction

The pipeline operates in three sequential stages, each building on the previous.

## Stage 1: Positivity Adjustment (N1)

To account for variable diagnostic testing coverage, we estimated an adjusted total case count (N1) by applying the Test Positivity Rate (TPR) of the same facility, month, and age group to presumed cases (P). The TPR was defined as TPR = C / TE. The presumed case burden (P) was estimated incorporating treatment data to capture patients who may have received antimalarial treatment without parasitological confirmation, using the treatment count after the check described above (TR ≤ TE + NC):

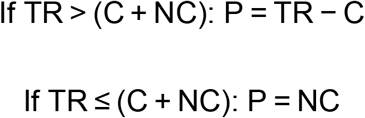

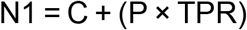

This adjustment follows the WHO adjustment for untested presumed cases [1] using facility- and age-specific positivity rates. Where no tests were recorded (TE = 0) N1 was set to zero.

## Stage 2: Short-Gap Interpolation (N2)

Reporting gaps were identified from zero-reporting months, in which zero values were simultaneously recorded across all malaria reporting variables (C, NC, TE, TR) for the facility, month and age group. Runs of four or more consecutive zero-reporting months were classified as structural reporting gaps, which were left missing in N2 and imputed in Stage 3. Zeros in shorter runs were evaluated with the plausibility test below and, if implausible, filled by linear interpolation, which outperformed the seasonal reconstruction on simulated gaps of one to three months (Supplementary Note 3). The full gap taxonomy and the treatment applied to each gap type are summarised in Supplementary Table 8.

Contiguous zero-reporting periods at the absolute beginning or end of a facility’s observation window were classified as temporal non-operation (facility not yet established, or permanently closed) and were excluded from all imputation procedures.

Runs of fewer than four zero-reporting months, and months with recorded cases or treatments but no tests (TE = 0), were evaluated with a plausibility test. The probability of observing a zero was computed under a negative binomial distribution (λ: mean N1 of the ±3 surrounding months, excluding other zeros under evaluation; k: estimated for each facility and age group; Supplementary Note 1). Zeros with P(X = 0) < 0.05 were considered implausible, classified as administrative missingness and imputed by linear interpolation (sensitivity analyses in Supplementary Note 1).

## Stage 3: Structural Gap Imputation (N3)

Each month of an internal structural gap (four or more consecutive months) was reconstructed as the facility’s level in the gap year multiplied by the district’s seasonal index for that month in the same year:

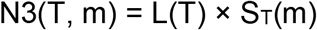

The level of the gap year, L(T), was the facility’s level in a nearby reference year k multiplied by the change (R) observed between k and T in the other facilities of the district that reported in both years, L(T) = L(k) × R. This captures district-wide changes in transmission, including those due to interventions. The seasonal index, S_T_(m), was the monthly pattern of the gap year in the other facilities of the district that reported in all twelve months of that year, so that imputed months follow the season as it occurred that year. The same pattern, for the reference year, was used to estimate L(k) when that year was only partly observed. A gap was reconstructed only if the facility had at least 24 valid months and the district had at least three other facilities reporting in both years compared and in all twelve months of the gap year. Otherwise, the whole gap was left unfilled, including every gap with months in which the entire district stopped reporting. Full details are given in Supplementary Note 4, and examples of facility series before and after imputation in Supplementary Fig. 1.

### Population Denominators and Incidence

Facility denominators were the official NMCP catchment populations (the population that NMCP registers assign to each facility’s catchment area). The registers cover 2017–2024, and the number of years with an official figure varies between facilities. Years without one, including 2025 for every facility, were projected with the change in the district’s INE projection. Official figures inconsistent with the district projection were excluded and projected in the same way. For facilities without any official figure, populations were estimated from Voronoi polygons around facility coordinates overlaid on WorldPop rasters [24], calibrated by province and year against the denominators of the facilities with official figures. District and provincial denominators were INE census projections [23]. Health-system incidence (cases per 1,000 population per year, both age groups combined) was computed at each pipeline stage, and annual district incidence was assigned to the WHO incidence strata (very low, <100; low, 100–249; moderate, 250–449; high, ≥450 cases per 1,000) [25].

### Validation, Disruption Analysis and Anomaly Screening

The two gap corrections were validated by withholding observed values in facilities with more than 95% reporting completeness (province-stratified random samples of 545 of 1,833 eligible facilities for short gaps and of 349 of 1,770 for prolonged interruptions). Short gaps (one to three months) and prolonged interruptions (four and six months) were simulated in observed series, the latter ten times per facility in different positions. The reconstructed values were compared with the withheld ones using Spearman’s rank correlation, mean absolute error and aggregate proportional bias (Table 1). Reconstructed values were also compared with linear interpolation, last observation carried forward and mean substitution (Supplementary Table 5).

National and district totals were compared with the standard completeness adjustment [1, 16, 17], which divides the positivity-adjusted cases (N1) by reporting completeness (the proportion of expected monthly reports received; Supplementary Table 6). Outpatient consultations, recorded on the same monthly form but not used by the correction, served as an independent check of whether months treated as missing had been reported at all.

Six candidate disruptions (armed conflict in Cabo Delgado, tropical cyclones, post-electoral unrest, mass malaria campaigns, the onset of COVID-19 and health worker strikes) were tested against the reporting-gap burden, all with the same procedure (Supplementary Table 4; Supplementary Note 2). For each district, this burden was measured as the change, from the same calendar months of earlier years, in the percentage of facility-months in structural gaps and in the percentage corrected by short-gap interpolation. Districts affected by an event were compared with the unaffected districts of the same provinces, and the difference was tested against 2,000 random reassignments of the affected-district label. Cyclone-affected districts were those with people affected in the records of the National Institute for Disaster Management and Risk Reduction (INGD) [26], and campaign districts came from the NMCP intervention inventory. Post-electoral unrest, COVID-19 and the health worker strikes of 2023 [27] and 2024 [28, 29] affected the whole country, so each was compared instead with the other windows of the same length in the series. Armed conflict, which displaced populations and closed health facilities [18] and was therefore expected to interrupt reporting, served as a positive control, to check that the test detects a known disruption. Its window (March–August 2020) was taken from published conflict reports [18, 19] and its seven core districts from a chronology of conflict events compiled from public reports [18, 19, 30–32]; these districts were compared with the rest of the country and excluded from every other test, as their reporting follows the conflict. As a negative control, the cyclone and campaign tests were repeated with their windows moved one year earlier, when no event should be found.

Reported values were also screened for anomalously high counts that could reflect recording errors, using median polish [33] and modified z-scores [34]. None was modified (Supplementary Table 7; Supplementary Fig. 6).

### Statistical Analysis

All analyses were performed in R version 4.4.0 [35], using the packages zoo (version 1.8-12) for linear interpolation [36], MASS (7.3-60.2) for negative binomial models [37], sf (1.0-20), deldir (2.0-4), raster (3.6-32) and exactextractr (0.10.0) for the Voronoi populations [38–41] and ggplot2 (4.0.2) for figures [42]. Temporal trends in the data-quality metrics of Fig. 1, in the national correction and in national incidence were estimated by ordinary least squares regression on annual values. Associations between candidate disruptions and the reporting-gap burden were assessed with two-sided permutation tests, and 95% confidence intervals for the cross-validation metrics were obtained from a 2,000-replicate cluster bootstrap over facilities, stratified by province. Statistical significance was set at p < 0.05.

### Ethics

This study used aggregated, non-identifiable routine surveillance data. Individual-level data were not accessed. The NMCP, Ministry of Health, authorised the use of these data for this study. The study was conducted under the GenMoz protocol, approved by the National Bioethics Committee for Health of the Ministry of Health of Mozambique (Comité Nacional de Bioética para Saúde; latest renewal ref. 570/CNBS/26).

## Inclusion and Ethics

The study was conducted with Mozambique’s National Malaria Control Programme, which provided the data, co-developed the correction framework and is represented among the authors, together with researchers from other Mozambican institutions. It addresses the programme’s use of routine data to stratify transmission and allocate interventions, and the code is openly available for this use.

## Use of Large Language Models

Claude (Anthropic) was used to help write and review the analysis code and to edit the manuscript text. The authors checked all code, results and text and take full responsibility for them.

## Data Availability

Anonymised, aggregated surveillance data are available from the National Malaria Control Programme of Mozambique (NMCP) for researchers who meet the criteria for access to confidential data, on request to Gerson Afai, NMCP.

## Code Availability

The analysis code is available at https://github.com/beatriz-arregui/dhis2-malaria-correction and archived in Zenodo (https://doi.org/10.5281/zenodo.25344289) [43].

## Data Availability

The routine surveillance data analysed in this study belong to the National Malaria Control Programme of Mozambique (NMCP) and are available from the NMCP, on request, to researchers who meet the criteria for access to confidential data (contact: Gerson Afai). All results produced in this study are contained in the manuscript and its Supplementary Information. The analysis code is available at https://github.com/beatriz-arregui/dhis2-malaria-correction and archived in Zenodo (version 1.0.0, https://doi.org/10.5281/zenodo.25344289).

https://doi.org/10.5281/zenodo.25344289

## Acknowledgements

We thank the GenMoz team at ISGlobal and CISM for their support throughout this work, and the health workers, the provincial, and district malaria focal points, and the district and provincial data managers of Mozambique who record and report routine malaria data to the DHIS2.

This work was supported financially by the Gates Foundation (INV-019032, AM and INV-067310, AM), the Government of Catalonia and co-financed by the European Social Fund of the EU (Agència de Gestió d’Ajuts Universitaris i de Recerca [AGAUR] SGR 01517 to AM). The project received support from the ‘la Caixa’ Foundation through a doctoral INPhINIT fellowship to BA-G (code LCF/BQ/DFR26/12001148) and a fellowship to AP (code LCF/BQ/PR24/12050009), and from the grant RYC2024-049740-I to AP by MICIU/AEI/10.13039/501100011033 and by “ESF+”. The Centro de Investigação em Saúde de Manhiça (CISM) is supported by the Government of Mozambique and the Spanish Agency for International Development Cooperation (AECID). This research is part of ISGlobal’s Program on the Molecular Mechanisms of Malaria which is partially supported by the Fundación Ramón Areces. We acknowledge support from the grant CEX2023-0001290-S funded by MCIN/AEI/10.13039/501100011033, and from the Generalitat de Catalunya through the CERCA Program. The funders of the study had no role in study design, data collection, data analysis, data interpretation, or writing of the report.

## Author Contributions

**Beatriz Arregui-Gallego:** Conceptualization, Data curation, Formal analysis, Funding acquisition, Methodology, Software, Validation, Visualization, Writing: original draft, Writing: review & editing.

**Alfa Moiane:** Resources, Methodology, Writing: review & editing.

**Gerson Afai:** Resources, Methodology, Writing: review & editing.

**Bernardete Rafael:** Resources, Methodology, Writing: review & editing.

**Kulssum Mussa:** Resources, Methodology.

**Beatriz Galatas:** Methodology, Writing: review & editing.

**Stélio Tembe:** Resources, Writing: review & editing.

**Alfredo Mayor:** Conceptualization, Funding acquisition, Methodology, Project administration, Resources, Supervision, Writing: review & editing. Established the collaboration between ISGlobal, CISM and the National Malaria Control Programme within which this work was conducted

**Arnau Pujol:** Conceptualization, Funding acquisition, Methodology, Supervision, Visualization, Writing: review & editing.

