## Supplementary Information (Supplementary Notes 1-4, Figures 1-6 and Tables 1-8) for "Routine malaria surveillance in Mozambique, 2017–2025: data quality and its effect on incidence estimates"

### Supplementary Note 1. Plausibility Test for Short Zeros (Stage 2)

For each zero, the expected count $\lambda$ was the mean N1 of the ±3 surrounding months, excluding months in structural gaps or outside the period of operation, the other zero months of the window (including the rest of the same run), and months with TE = 0 but other recorded values, whose N1 is zero by construction. Zeros in runs of two or three were thus evaluated against the same reference months as an isolated zero. Zeros with no valid reference month were retained. The probability of a zero was $P(X = 0 \mid \lambda, k) = (k / (k + \lambda))^k$, where $k$ is the negative binomial dispersion parameter ($Var(X) = \lambda + \lambda^2/k$).

The dispersion parameter $k$ was estimated separately for each facility and age group by maximum likelihood, from a negative binomial regression of monthly N1 on year and calendar month (MASS [1]). Only months in which the facility was operating, outside structural gaps and excluding the zeros under evaluation, were used, so that missing reports would not inflate the estimated variability. A series received its own estimate if it had at least 36 such months, at least 12 of them with cases and observations in all twelve calendar months; otherwise, $k$ was set to the median of the facilities in the same district with their own estimate, or of the province when fewer than three facilities in the district had one.

In sensitivity analyses, the cases added by N2 changed by at most 0.11% with other distributions (Poisson; a common $k$ between 2 and 10) and with expected counts that accounted for seasonality or district trends or the other zero monthsdistrict trends or included the other zero months of the window. Reducing the window for $\lambda$ to ±1 month reduced the cases added by N2 by 2.1%; extending it to ±6 months changed them by less than 0.01%.

### Supplementary Note 2. Tests of Candidate Disruptions

Two outcomes were tested, the percentage of facility-months in structural gaps and the percentage of reported facility-months corrected by short-gap interpolation. For each district and event, the excess was the mean of each outcome over the event window minus its mean over the same calendar months of earlier years only (2017–2019 for armed conflict, the two preceding years for the other events). The statistic was the difference in mean excess between affected and unaffected districts, compared with 2,000 random reassignments of the affected-district label (two-sided; significance at $p < 0.05$); comparisons with fewer than three districts on either side were not evaluated. The seven core conflict districts were excluded from every test other than the conflict test, so that changes driven by the conflict were not attributed to other events. The conflict window overlaps with the onset of COVID-19, but both groups of the conflict test were exposed to the pandemic simultaneously. Disruptions not on the list were sought as months in which the percentage of facility-months in structural gaps outside Cabo Delgado exceeded the median of the series by more than three scaled median absolute deviations.

Cyclone-affected districts were those with people affected in the INGD records compiled by the United Nations Office for the Coordination of Humanitarian Affairs (OCHA) [2], compared with the other districts of the same provinces in the month of landfall and the following month. Eleven storms from Idai (2019) to Jude (2025) were tested. For mass malaria campaigns, the districts of each spraying, chemoprevention or mass drug administration campaign were compared with the other districts of their provinces during the campaign months. The twelve testable campaigns were pooled in one test, permuting the campaign label only among the districts compared for each campaign. The seasonal chemoprevention campaigns that covered every district of Nampula were not tested, as they left no comparison district. Events affecting the whole country, namely the post-electoral unrest (October 2024–January 2025), the onset of COVID-19 (March–August 2020) and the health worker strikes (July–August 2023 [3] and April–May 2024 [4, 5]), were compared, for all districts, with the other windows of the same length in the series (66, 60 and 72 windows, respectively). Their p values were adjusted for the two outcomes by the Westfall-Young minimum-p permutation method.

Outside Cabo Delgado, 85 of 159 structural gaps (53.5%) began in the rainy season, between December and April, against 41.7% expected if they were evenly spread across the year. This excess may reflect rainfall, workload during the transmission peak or cyclones.

### Supplementary Note 3. Choice of Reconstruction Method by Gap Length

To compare reconstruction methods and select one for each gap length, gaps of one to six months were simulated and filled by N3, linear interpolation, last observation carried forward and the facility’s monthly or annual mean (Supplementary Table 5). The gaps were placed in the facilities used to validate structural gap imputation in Table 1, as N3 requires at least 24 valid months. Linear interpolation was more accurate for gaps of one to three months. For gaps of four to six months, N3 ranked withheld values slightly better with similar absolute errors, and both outperformed carry-forward and mean substitution. N3 was retained for these longer gaps because, unlike interpolation, it draws on the district’s reporting during the gap itself, and can therefore follow the seasonal peak and any district-wide change within it. As simulated gaps fall inside otherwise continuously reporting periods, they cannot directly evaluate the reconstruction of genuine structural closures.

### Supplementary Note 4. Structural Gap Imputation (N3)

Each month of a structural gap was estimated as the facility’s level in the gap year multiplied by the district’s seasonal index for that month in the same year. For example, if a facility averaged 100 cases per month in the gap year and March of that year was 30% above the annual mean in its district, the March estimate is 130 cases. All quantities were computed separately for each age group from valid months, that is, months in operation and outside structural gaps, with short zeros entering at their Stage 2 interpolated values. Facilities with fewer than 24 valid months were not imputed.

Step 1. Seasonal pattern of the district in a given year. For a year $y$, $D(y, m)$ is the mean count in calendar month $m$ of the other facilities of the district that reported in all twelve months of $y$, and $D(y)$ its mean over the twelve months. The seasonal pattern of that year is:

$$S_y(m) = D(y, m) / D(y)$$

Using the same facilities in every month ensures that the pattern reflects the season rather than changes in which facilities reported. The pattern was computed only when at least three such facilities existed.

Step 2. Level of the reference year. The level $L(k)$ is the facility’s expected mean monthly count in a reference year $k$ near the gap. As $k$ may be only partly observed, the facility’s observed counts $x(k, m)$, its N2 counts in calendar month $m$ of year $k$, were divided by the seasonal weight of the same months in the district’s pattern of that year:

$$L(k) = \Sigma\, x(k, m) / \Sigma\, S_k(m), \text{ both sums over the observed months of } k$$

This avoids underestimating the level of a year observed only in the low-transmission season. For a fully observed year, $L(k)$ is simply the mean monthly count. Where $S_k$ could not be computed, the district’s typical profile was used instead, that is, the median across all years of each month relative to its year’s level.

Step 3. Level of the gap year. The level of the reference year was carried forward with the change observed in the district between $k$ and the gap year $T$:

$$L(T) = L(k) \times R$$

where $R$ is the ratio between years $T$ and $k$ of the mean monthly count of the other facilities of the district that reported at least three valid months in both years. The ratio therefore compares the same facilities and is not affected by facilities opening or closing. The reference year was the first eligible year in the order $T - 1$, $T + 1$, $T - 2$, $T + 2$. A year was eligible when at least three such facilities existed and the facility itself had at least three valid months in $k$. If no year was eligible, the gap was not imputed.

Step 4. Monthly estimates. Each gap month was estimated as

$$N3(T, m) = L(T) \times S_T(m)$$

where $S_T$ is the district’s pattern of the gap year (Step 1). If $S_T$ or the district’s typical profile (Step 2) could not be computed, the gap was not imputed. Imputed months therefore follow the season as it occurred that year, including atypical seasons such as those after tropical cyclones. Gaps spanning more than one calendar year used the level and pattern of each year, and observed months kept their reported values. A gap was filled only if every one of its months could be estimated. Otherwise the whole gap was left unfilled, as a partly filled gap gives an annual total that is neither the observed value nor a complete reconstruction. This applies to every gap with months in which the whole district stopped reporting. Facility series before and after imputation are shown in Supplementary Fig. 1.

Supplementary Fig. 1. Facility series before and after structural gap imputation.

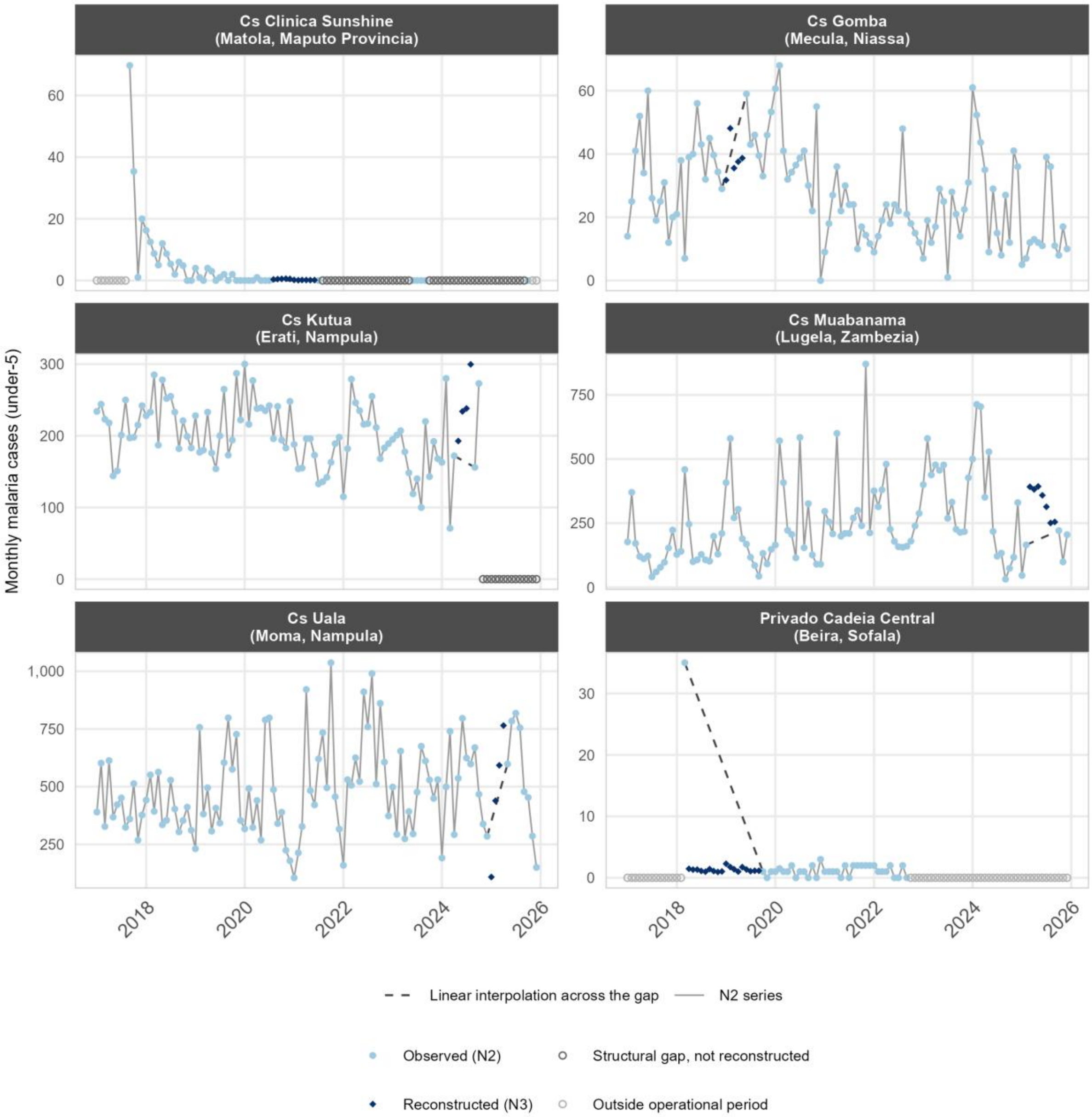


Monthly malaria cases (under-5) for a random sample of six facilities with at least three gap-months reconstructed by structural gap imputation, 2017–2025. Grey line and light points: N2 series, the input to structural gap imputation, which is undefined during structural gaps and outside the facility's operational period. Dark diamonds: months reconstructed by N3. Dashed line: linear interpolation across the same gaps, joining the last observed month before each gap to the first observed month after it. Open circles on the horizontal axis: structural-gap months that were not reconstructed (dark grey) and months outside the facility's operational period (light grey). Point estimates are shown without uncertainty bands.

Supplementary Fig. 2. Provincial trends in short-gap interpolation and structural gaps.

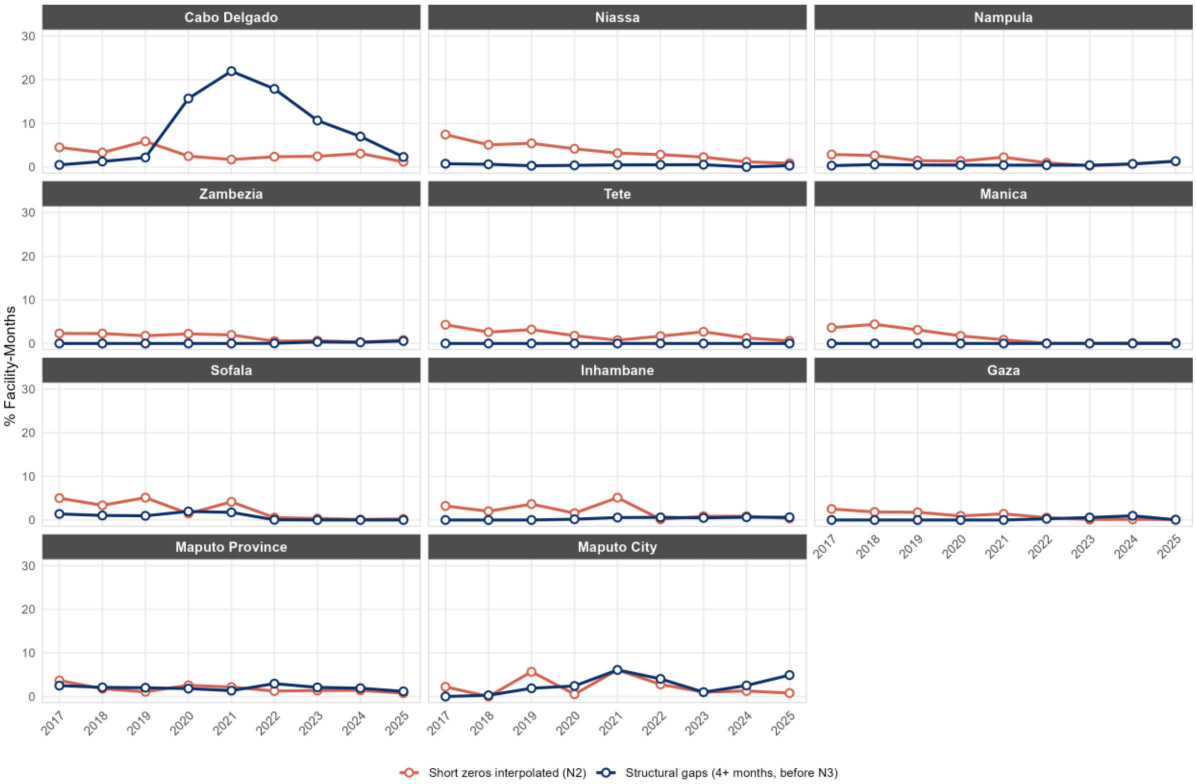


Provincial trends in short-gap interpolation and structural gaps as a percentage of facility-months, 2017–2025, with one panel per province on a shared y-axis. Salmon-red: short anomalous zeros interpolated (N2); dark blue: structural gaps (four or more consecutive zero-reporting months), whether reconstructed by N3 or not.

Supplementary Fig. 3. Cleaned versus corrected case series by province.

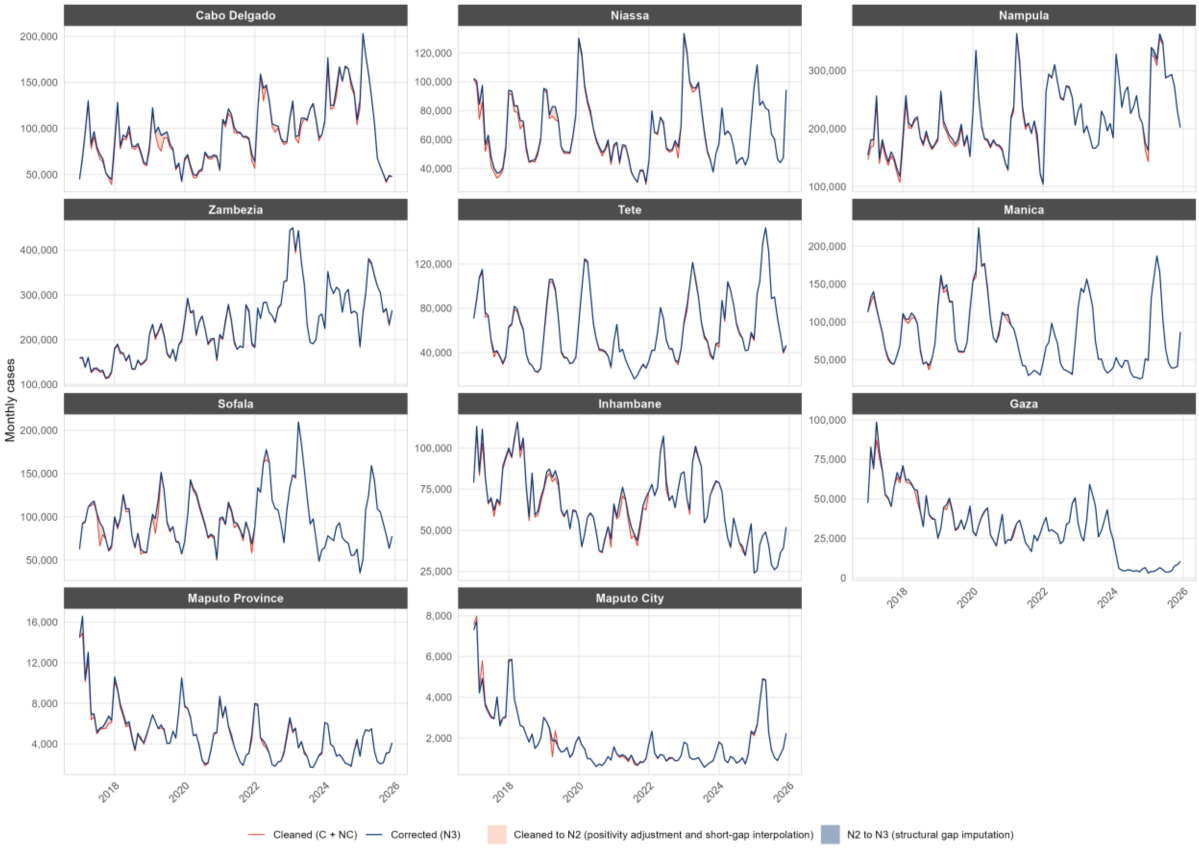


Monthly cleaned versus corrected (N3) malaria cases by province, 2017–2025. Red line: cleaned cases (C + NC); dark blue line: corrected (N3) cases. Salmon-shaded areas: cases added by the positivity adjustment and short-gap interpolation (cleaned to N2); dark blue-shaded areas: cases added by structural gap imputation (N2 to N3). Provinces ordered geographically from north to south.

Supplementary Fig. 4. Percentage change from cleaned to corrected cases by province.

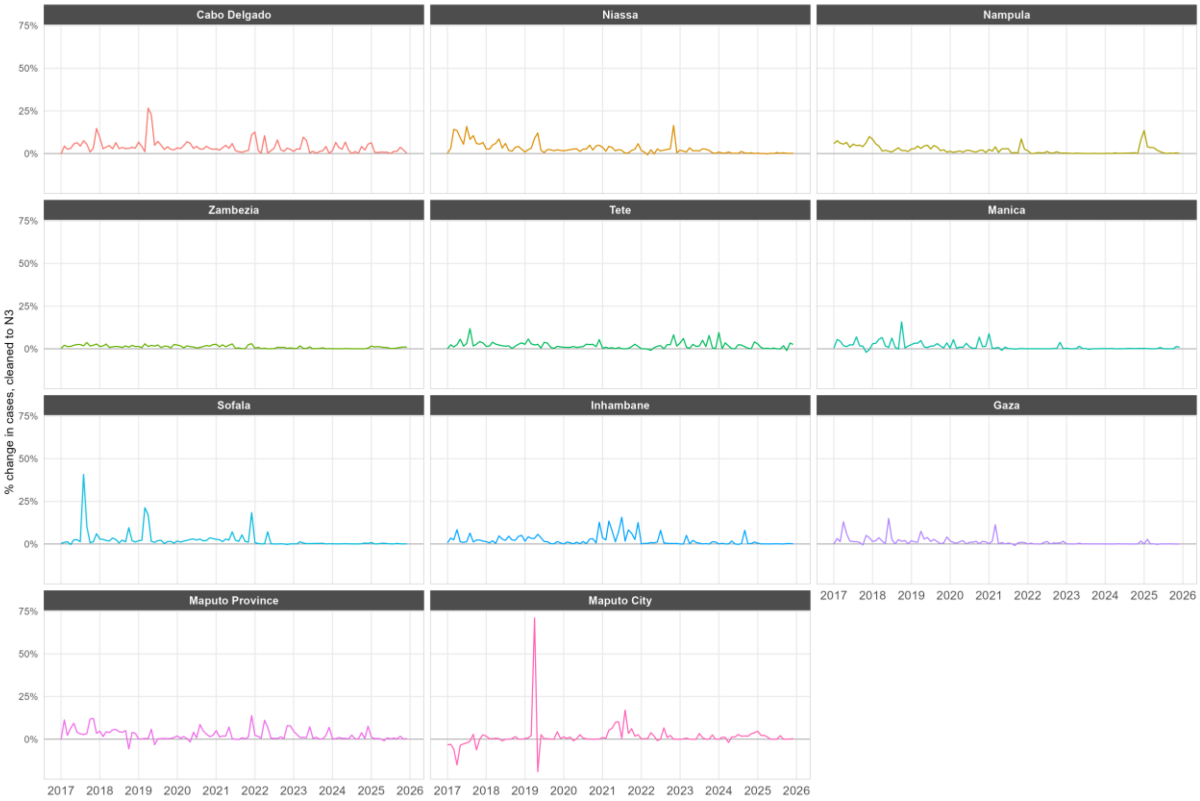


Monthly percentage change in cases from the cleaned to the corrected (N3) series, by province, 2017–2025. All panels share a common vertical scale. Values above zero are cases added by correction. Negative values correspond to province-months with many non-confirmed cases, which the positivity adjustment counts only in proportion to the test positivity rate, or in which treatment counts were limited to TE + NC (see Methods). Provinces ordered geographically from north to south.

### Supplementary Fig. 5. Annual incidence maps at each correction stage.

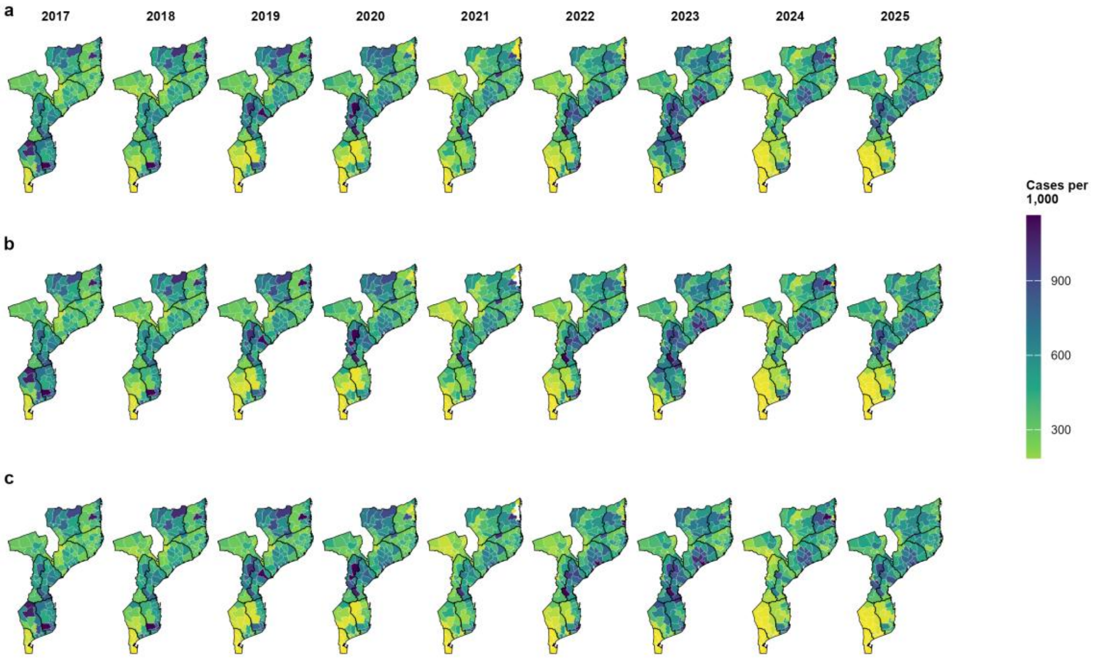


Annual health-system malaria incidence per 1,000 by district at each correction stage, 2017–2025. (a) N1, positivity-adjusted. (b) N2, after short-gap interpolation. (c) N3, after structural gap imputation. All panels share a single colour scale. Maputo City’s seven urban districts are shown as one district.

Supplementary Fig. 6. Screening of anomalous reported values.

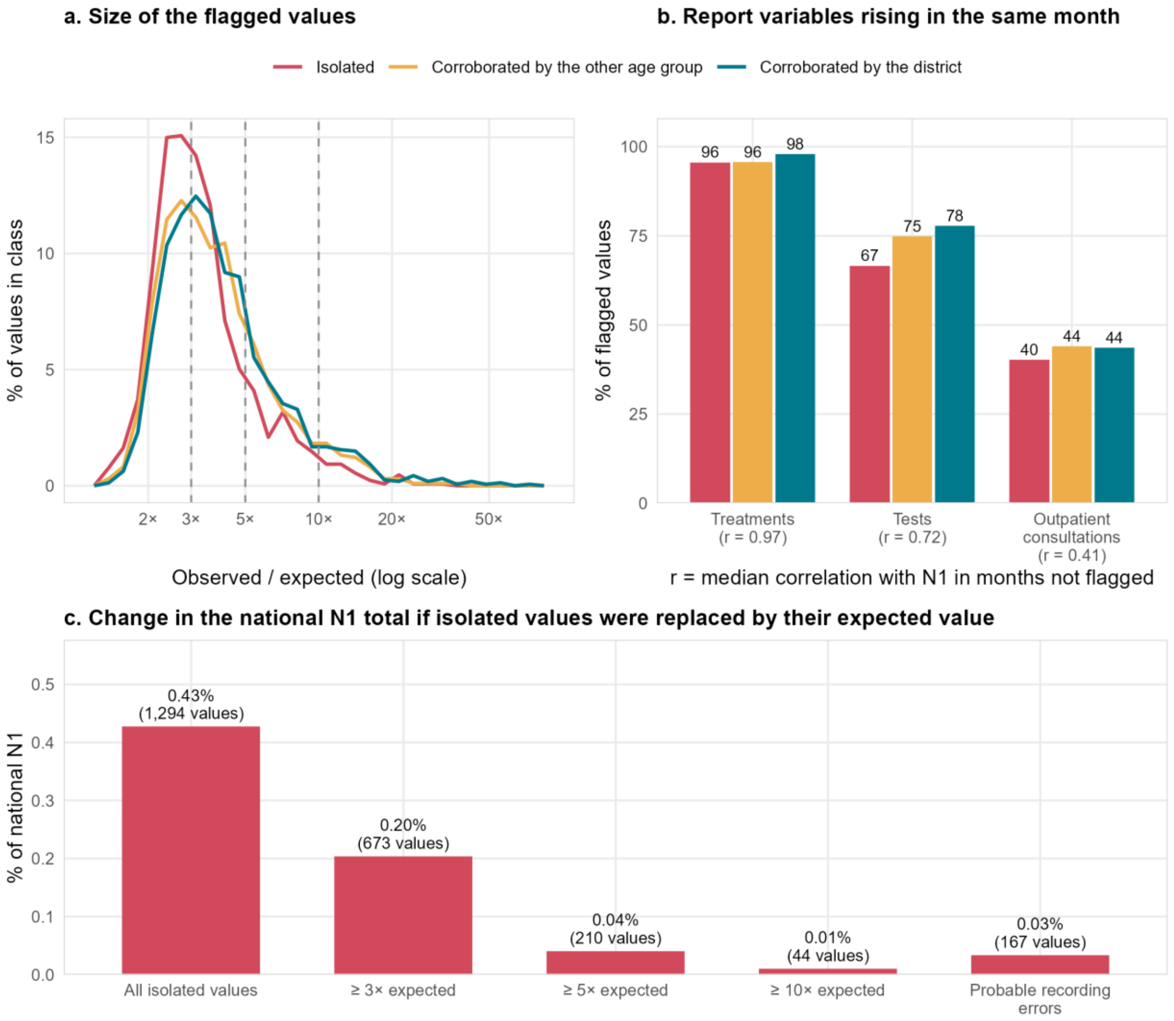


Screening of anomalous reported values, 2017–2025. (a) Distribution of the flagged values by the ratio of the observed to the expected N1, by class: isolated, corroborated by the other age group of the same facility, and corroborated by the other facilities of the district. (b) Percentage of flagged values in which treatments, tests and all-cause outpatient consultations of the same facility, month and age group also rose (z-score $> 2$; consultations among values with consultations reported); r is the median Spearman correlation between the residuals of each variable and those of N1 in the months not flagged. (c) Reduction in the national N1 total if isolated values were replaced by their expected value: all isolated values, those at least three, five and ten times their expected value, and those with a pattern suggestive of a recording error (definitions in Supplementary Table 7).

Supplementary Table 1. Coverage of structural gap imputation (N3) by province.

| **Province** | **Under 5 years** | | | **5 years and older** | | |
|---|---|---|---|---|---|---|
| | Gap-months | Reconstructed | % | Gap-months | Reconstructed | % |
| Cabo Delgado | 1,099 | 158 | 14.4% | 1,136 | 196 | 17.3% |
| Maputo Province | 223 | 145 | 65.0% | 171 | 158 | 92.4% |
| Sofala | 136 | 136 | 100.0% | 123 | 123 | 100.0% |
| Nampula | 145 | 35 | 24.1% | 49 | 35 | 71.4% |
| Niassa | 80 | 72 | 90.0% | 81 | 73 | 90.1% |
| Maputo City | 98 | 23 | 23.5% | 51 | 14 | 27.5% |
| Inhambane | 57 | 24 | 42.1% | 24 | 24 | 100.0% |
| Zambezia | 42 | 26 | 61.9% | 26 | 26 | 100.0% |
| Gaza | 36 | 11 | 30.6% | 4 | 4 | 100.0% |
| Manica | 0 | 0 | — | 0 | 0 | — |
| Tete | 0 | 0 | — | 0 | 0 | — |
| National total | 1,916 | 630 | 32.9% | 1,665 | 653 | 39.2% |

Gap-months: facility-month-age-group observations in internal structural gaps; Reconstructed: gap-months reconstructed by N3; % = reconstructed / gap-months. Provinces are ordered by total gap-months; counts cover all facilities over the study period (January 2017 to December 2025).

Supplementary Table 2. Impact of each correction stage on annual incidence: district-years and national incidence.

**A. Change in annual district incidence by correction stage (1,446 district-years)**

| | Reported to cleaned | Cleaned to N1 | N1 to N2 | N2 to N3 | Cleaned to N3 | Reported to N3 |
|---|---|---|---|---|---|---|
| Increased | 0 | 562 | 854 | 71 | 974 | 782 |
| Decreased | 600 | 136 | 0 | 0 | 58 | 190 |
| Median absolute change among those changed (%) | 1.0 | 0.4 | 1.3 | 1.8 | 1.4 | 0.8 |
| Absolute change > 5% | 28 | 22 | 136 | 16 | 187 | 141 |
| > 10% | 4 | 7 | 48 | 9 | 62 | 46 |
| > 20% | 0 | 0 | 9 | 3 | 17 | 13 |
| Largest decrease (%) | −19.4 | −10.0 | 0.0 | 0.0 | −9.4 | −9.4 |
| Largest increase (%) | 0.0 | 15.8 | 42.5 | 33.0 | 68.9 | 68.9 |
| Higher WHO stratum | 0 | 9 | 20 | 3 | 32 | 24 |
| Lower WHO stratum | 8 | 0 | 0 | 0 | 0 | 0 |

**B. National incidence per 1,000 by year and stage**

| Year | Population | Reported | Cleaned | N1 | N2 | N3 | N3 vs cleaned (%) |
|---|---|---|---|---|---|---|---|
| 2017 | 27,864,269 | 355.1 | 347.2 | 350.8 | 360.6 | 360.9 | 3.96 |
| 2018 | 28,585,723 | 361.6 | 355.4 | 357.7 | 364.8 | 365.2 | 2.76 |
| 2019 | 29,318,306 | 371.7 | 367.4 | 370.5 | 378.5 | 379.0 | 3.14 |
| 2020 | 30,066,648 | 376.7 | 373.4 | 374.8 | 379.0 | 380.0 | 1.75 |
| 2021 | 30,496,623 | 331.4 | 328.5 | 329.1 | 335.9 | 336.8 | 2.50 |
| 2022 | 31,616,081 | 392.1 | 391.6 | 391.7 | 395.2 | 395.5 | 1.01 |
| 2023 | 32,419,740 | 408.3 | 408.0 | 408.2 | 411.0 | 411.2 | 0.79 |
| 2024 | 33,244,415 | 349.4 | 349.1 | 349.2 | 351.7 | 351.9 | 0.81 |
| 2025 | 34,090,465 | 377.1 | 376.8 | 376.9 | 378.8 | 380.6 | 0.99 |
| **Change 2017–2025 (%)** | **-** | **6.2** | **8.5** | **7.4** | **5.0** | **5.4** | **-** |

Incidence = cases / population × 1,000. Reported: C + NC before the C > TE rule. Cleaned: C + NC after data cleaning (Methods). District-years: the 1,446 with at least one report. The three with no report (Macomia, Mocimboa da Praia and Quissanga, 2021) are excluded because their incidence is undefined, and their population is left out of the national incidence in part B. Increases and decreases: changes of at least 0.1%. Medians are over the 1,446 district-years. WHO strata: very low $< 100$, low 100–249, moderate 250–449 and high $\geq 450$ cases per 1,000 per year [6].

Supplementary Table 3. District-years that moved to another WHO incidence stratum after correction.

| Province | District | Year | Cleaned | N1 | N2 | N3 | Stratum (cleaned → N3) | Crossed at |
|---|---|---|---|---|---|---|---|---|
| Cabo Delgado | Ibo | 2020 | 187.7 | 188.2 | 268.2 | 268.2 | Low → Moderate | Short-gap interpolation |
| Cabo Delgado | Macomia | 2019 | 426.8 | 431.0 | 517.9 | 527.3 | Moderate → High | Short-gap interpolation |
| Cabo Delgado | Mueda | 2017 | 237.6 | 237.7 | 259.1 | 259.1 | Low → Moderate | Short-gap interpolation |
| Cabo Delgado | Namuno | 2018 | 244.0 | 245.2 | 268.1 | 268.1 | Low → Moderate | Short-gap interpolation |
| Cabo Delgado | Nangade | 2018 | 348.1 | 386.6 | 429.2 | 477.8 | Moderate → High | Structural gap imputation |
| Cabo Delgado | Nangade | 2021 | 390.3 | 391.4 | 394.6 | 469.3 | Moderate → High | Structural gap imputation |
| Gaza | Chicualacuala | 2021 | 219.2 | 219.2 | 274.7 | 274.7 | Low → Moderate | Short-gap interpolation |
| Inhambane | Cidade de Inhambane | 2020 | 247.8 | 248.0 | 253.5 | 253.5 | Low → Moderate | Short-gap interpolation |
| Inhambane | Funhalouro | 2017 | 449.1 | 449.7 | 453.4 | 453.4 | Moderate → High | Short-gap interpolation |
| Inhambane | Inhassoro | 2019 | 422.8 | 424.0 | 461.9 | 461.9 | Moderate → High | Short-gap interpolation |
| Inhambane | Mabote | 2019 | 83.2 | 85.1 | 101.3 | 101.3 | Very low → Low | Short-gap interpolation |
| Inhambane | Mabote | 2021 | 183.7 | 183.7 | 233.3 | 310.3 | Low → Moderate | Structural gap imputation |
| Inhambane | Morrumbene | 2021 | 438.6 | 437.1 | 470.7 | 470.7 | Moderate → High | Short-gap interpolation |
| Manica | Barue | 2018 | 448.8 | 459.2 | 470.5 | 470.5 | Moderate → High | Positivity adjustment |
| Manica | Gondola | 2018 | 449.9 | 450.4 | 454.1 | 454.1 | Moderate → High | Positivity adjustment |
| Manica | Macate | 2018 | 398.2 | 398.2 | 489.0 | 489.0 | Moderate → High | Short-gap interpolation |

| | | | | | | | | |
|---|---|---|---|---|---|---|---|---|
| Manica | Tambara | 2017 | 445.4 | 451.8 | 513.3 | 513.3 | Moderate → High | Positivity adjustment |
| Nampula | Lalaua | 2017 | 444.9 | 447.8 | 467.4 | 467.4 | Moderate → High | Short-gap interpolation |
| Nampula | Larde | 2022 | 423.1 | 423.3 | 508.0 | 508.0 | Moderate → High | Short-gap interpolation |
| Nampula | Liupo | 2019 | 447.3 | 466.8 | 485.9 | 485.9 | Moderate → High | Positivity adjustment |
| Nampula | Meconta | 2017 | 231.8 | 258.4 | 258.4 | 258.4 | Low → Moderate | Positivity adjustment |
| Nampula | Meconta | 2018 | 244.3 | 269.5 | 269.5 | 269.5 | Low → Moderate | Positivity adjustment |
| Nampula | Monapo | 2017 | 245.9 | 259.1 | 268.3 | 268.3 | Low → Moderate | Positivity adjustment |
| Nampula | Mossuril | 2019 | 447.5 | 452.1 | 454.7 | 454.7 | Moderate → High | Positivity adjustment |
| Nampula | Muecate | 2017 | 445.4 | 449.1 | 458.2 | 458.2 | Moderate → High | Short-gap interpolation |
| Nampula | Nampula Cidade | 2017 | 421.5 | 452.5 | 459.4 | 459.4 | Moderate → High | Positivity adjustment |
| Niassa | Marrupa | 2017 | 425.6 | 434.3 | 477.9 | 477.9 | Moderate → High | Short-gap interpolation |
| Sofala | Dondo | 2019 | 423.3 | 424.6 | 451.8 | 453.5 | Moderate → High | Short-gap interpolation |
| Sofala | Muanza | 2021 | 442.5 | 443.4 | 489.9 | 489.9 | Moderate → High | Short-gap interpolation |
| Tete | Changara | 2019 | 247.7 | 248.6 | 255.9 | 255.9 | Low → Moderate | Short-gap interpolation |
| Zambezia | Molumbo | 2021 | 94.9 | 95.2 | 103.8 | 103.8 | Very low → Low | Short-gap interpolation |
| Zambezia | Quelimane | 2021 | 443.8 | 443.2 | 455.8 | 455.8 | Moderate → High | Short-gap interpolation |

Incidence = cases / population × 1,000 at each stage. In 25 of the 32 district-years, cleaned incidence was within 10% of the threshold crossed. No district-year moved to a lower stratum. WHO strata as in Supplementary Table 2.

Supplementary Table 4. Disruptions tested against the reporting-gap burden.

| Disruption | Districts compared | Period | Structural gaps | | Short-gap interpolation | | Result |
|---|---|---|---|---|---|---|---|
| | | | **Difference (pp)** | **p** | **Difference (pp)** | **p** | |
| Armed conflict, Cabo Delgado (positive control) | 7 core conflict districts vs the other 154 districts | Mar–Aug 2020, vs the same months 1–3 years earlier | +54.77 | $< 0.001$ | - | - | Increase |
| Tropical cyclones (Idai, Kenneth, Chalane, Eloise, Ana, Gombe, Freddy, Filipo, Chido, Dikeledi, Jude) | Districts with people affected vs the other districts of the same provinces (11 storms) | Month of landfall and the following month, vs the same months 1–2 years earlier | −0.25 to +1.70 | 0.052 | −2.09 to +4.42 | 0.11 | No change |
| Post-electoral unrest, 2024–25 | All districts | Oct 2024–Jan 2025, vs 66 other four-month windows | +0.20 | 0.84 | +0.76 | 0.72 | No change |
| Mass malaria campaigns (IRS, SMC, MDA, PMC) | Districts of each campaign vs the other districts of their provinces (12 of 15 campaigns, pooled) | Campaign months, vs the same months 1–2 years earlier | +0.02 | 0.96 | +0.53 | 0.35 | No change |
| COVID-19 onset, 2020 | All districts | Mar–Aug 2020, vs 60 other six-month windows | +0.28 | 0.57 | −0.98 | 0.066 | No change |
| Health worker strikes, 2023 and 2024 | All districts | Jul–Aug 2023 and Apr–May 2024, each vs 72 other two-month windows | −0.33 to −0.26 | 0.56 | −0.30 | 0.96 | No change |

Positive differences indicate more reporting gaps in affected districts. Where a row covers several events (cyclones, strikes), the range of differences and the smallest p are shown; p values are unadjusted except for events affecting the whole country, which are adjusted for the two outcomes. Core conflict districts: Macomia, Meluco, Mocimboa da Praia, Muidumbe, Nangade, Palma and Quissanga. With every cyclone and campaign window moved one year earlier (negative control), 1 of 30 comparisons reached $p < 0.05$, against 1.5 expected by chance. Methods in Supplementary Note 2. IRS: indoor residual spraying; SMC: seasonal malaria chemoprevention; MDA: mass drug administration; PMC: perennial malaria chemoprevention; pp: percentage points.

Supplementary Table 5. Cross-validation of the seasonal reconstruction (N3) versus linear interpolation and simple substitutes, by gap length.

| Method | Gap (months) | N obs. | Spearman $\rho$ | MAE | RMSE | Bias (%) | Within ±10% | Within ±25% |
|---|---|---|---|---|---|---|---|---|
| N3 (district ratio + seasonal profile) | 1 | 339 | 0.887 | 154.8 | 268.6 | +4.9 | 15.6% | 40.1% |
| Linear interpolation (as in N2) | 1 | 339 | 0.932 | 119.9 | 226.8 | +2.3 | 22.7% | 54.0% |
| LOCF | 1 | 339 | 0.886 | 147.1 | 253.9 | +1.6 | 17.4% | 43.1% |
| Facility monthly mean | 1 | 339 | 0.807 | 208.9 | 342.3 | +4.6 | 12.4% | 32.7% |
| Facility annual mean | 1 | 339 | 0.786 | 228.8 | 418.6 | +6.7 | 15.3% | 31.6% |
| N3 (district ratio + seasonal profile) | 2 | 674 | 0.899 | 162.4 | 331.0 | +3.7 | 17.7% | 43.5% |
| Linear interpolation (as in N2) | 2 | 674 | 0.916 | 142.7 | 260.9 | +2.1 | 20.5% | 47.5% |
| LOCF | 2 | 674 | 0.860 | 180.1 | 327.3 | +2.1 | 16.5% | 40.1% |
| Facility monthly mean | 2 | 674 | 0.806 | 228.5 | 460.9 | +3.9 | 13.5% | 31.8% |
| Facility annual mean | 2 | 674 | 0.784 | 238.8 | 443.6 | +3.8 | 10.8% | 28.8% |
| N3 (district ratio + seasonal profile) | 3 | 1,014 | 0.910 | 164.6 | 321.5 | −1.2 | 17.7% | 44.7% |
| Linear interpolation (as in N2) | 3 | 1,014 | 0.924 | 162.2 | 311.9 | −3.2 | 19.2% | 48.9% |
| LOCF | 3 | 1,014 | 0.860 | 204.0 | 409.2 | +1.7 | 17.3% | 38.4% |

| | | | | | | | | |
|---|---|---|---|---|---|---|---|---|
| Facility monthly mean | 3 | 1,014 | 0.840 | 245.2 | 504.1 | −7.4 | 13.7% | 31.2% |
| Facility annual mean | 3 | 1,014 | 0.821 | 252.3 | 504.1 | −7.6 | 11.5% | 30.2% |
| N3 (district ratio + seasonal profile) | 4 | 1,362 | 0.888 | 178.3 | 388.3 | +4.0 | 15.9% | 42.5% |
| Linear interpolation (as in N2) | 4 | 1,362 | 0.889 | 169.1 | 383.7 | −3.3 | 18.4% | 44.9% |
| LOCF | 4 | 1,362 | 0.796 | 235.6 | 520.5 | −4.8 | 14.5% | 35.3% |
| Facility monthly mean | 4 | 1,362 | 0.817 | 220.2 | 393.4 | +2.4 | 13.4% | 32.5% |
| Facility annual mean | 4 | 1,362 | 0.780 | 231.8 | 433.1 | +1.1 | 13.3% | 32.1% |
| N3 (district ratio + seasonal profile) | 5 | 1,696 | 0.907 | 167.5 | 323.8 | +0.1 | 19.5% | 44.9% |
| Linear interpolation (as in N2) | 5 | 1,696 | 0.895 | 166.3 | 297.2 | −3.0 | 17.8% | 42.8% |
| LOCF | 5 | 1,696 | 0.814 | 221.7 | 399.9 | −2.1 | 13.4% | 33.7% |
| Facility monthly mean | 5 | 1,696 | 0.817 | 223.7 | 414.1 | +1.8 | 13.8% | 35.1% |
| Facility annual mean | 5 | 1,696 | 0.796 | 228.6 | 402.3 | +0.2 | 12.3% | 31.3% |
| N3 (district ratio + seasonal profile) | 6 | 2,049 | 0.901 | 158.8 | 312.3 | +1.5 | 17.6% | 42.1% |
| Linear interpolation (as in N2) | 6 | 2,049 | 0.873 | 162.5 | 291.5 | −3.6 | 18.4% | 42.0% |

| | | | | | | | | |
|---|---|---|---|---|---|---|---|---|
| LOCF | 6 | 2,049 | 0.775 | 221.7 | 406.1 | −6.3 | 12.9% | 31.0% |
| Facility monthly mean | 6 | 2,049 | 0.821 | 225.4 | 417.6 | +8.7 | 12.5% | 32.3% |
| Facility annual mean | 6 | 2,049 | 0.801 | 225.5 | 403.9 | +6.4 | 13.2% | 31.9% |

LOCF: last observation carried forward. Facility monthly mean: the facility's mean for the same calendar month in other years. Facility annual mean: the facility's mean over all its valid months. Both means exclude the withheld gap. One gap of each length was withheld per facility, in the facilities used to validate N3 in Table 1, and all methods are scored on the same gap-months. MAE and RMSE in cases/month; Bias = $(\Sigma \text{ estimated} - \Sigma \text{ true}) / \Sigma \text{ true} \times 100$; Within ±10% or ±25%: share of gap-months with $|\text{estimated} - \text{true}| / (\text{true} + 1) \leq 10\%$ or 25%.

Supplementary Table 6. Corrected series (N3) versus the standard completeness adjustment, national totals by year.

| Year | Reporting completeness (%) | N3 | Standard adjustment | Difference (%) |
| --- | --- | --- | --- | --- |
| 2017 | 98.4 | 10,056,584 | 10,133,436 | +0.76 |
| 2018 | 98.8 | 10,440,303 | 10,520,954 | +0.77 |
| 2019 | 98.4 | 11,110,198 | 11,156,520 | +0.42 |
| 2020 | 98.0 | 11,424,229 | 11,564,959 | +1.23 |
| 2021 | 96.7 | 10,270,429 | 10,420,084 | +1.46 |
| 2022 | 97.6 | 12,505,137 | 12,758,410 | +2.03 |
| 2023 | 98.3 | 13,331,192 | 13,595,958 | +1.99 |
| 2024 | 98.8 | 11,700,235 | 11,872,210 | +1.47 |
| 2025 | 99.0 | 12,974,241 | 13,038,890 | +0.50 |
| 2017–2025 | 98.2 | 103,812,546 | 105,061,422 | +1.20 |

Standard adjustment: N1 of the received forms divided by reporting completeness (facility-months with a received form / facility-months expected), by district-year, summed to national level. A monthly form was considered received when it recorded any non-zero malaria value (including records with confirmed cases above tests, and months without tests), any outpatient consultation, or zero values judged plausible in Stage 2; expected facility-months are those in operation, plus any month with a received form. Difference = (standard adjustment − N3) / N3 × 100. At district level (1,446 district-years with at least one received form), Spearman’s $\rho = 0.994$; in ten district-years of Cabo Delgado with 10–33% reporting completeness, the standard adjustment exceeded N3 by a factor of 3.0 to 10.3 (Muidumbe 2020–2023, Quissanga 2020, 2022 and 2024, Mocimboa da Praia 2020 and 2022, and Palma 2021).

Supplementary Table 7. Definitions and thresholds used to screen anomalous reported values.

| Step | Definition | Threshold |
| --- | --- | --- |
| 1. Series screened | Monthly N1 of each facility and age group, excluding months interpolated in Stage 2, structural gaps and months outside operation | $\geq 24$ months |
| 2. Expected value | Value expected for that month from the facility's level in that year and its usual seasonal pattern (median polish [7]) | - |
| 3. Deviation | Distance from the expected value, in units of the facility's usual month-to-month variation (modified z-score [8]) | - |
| 4. Flag | Value far above its expected value | $z > 3.5$ [8] and $\geq 10$ cases above expected |
| 5. Corroboration by the district | Other facilities of the district also above their expected value in the same month and age group | $\geq 3$ facilities and median $z \geq 1$ |
| 6. Corroboration by the other age group | Other age group of the same facility also above its expected value in the same month | $z \geq 2$ |
| 7. Class | Corroborated if step 5 or 6 is met (step 5 checked first); otherwise isolated | - |
| 8. Report variables | Tests, treatments and outpatient consultations of the same facility, month and age group, each compared with its own expected value (steps 2–3) | Rise if $z > 2$ |
| 9. Probable recording error (isolated values only) | (a) none of the report variables rises; (b) the other age group is far below its expected value or not reported; (c) fewer treatments than half the confirmed cases | (b) $z < -2$; (c) $TR < 0.5 \times C$ |
| 10. Handling | Not corrected. Effect estimated by replacing each value with its expected value; values listed for verification against facility registers | - |

Supplementary Table 8. Gap taxonomy: classification and treatment of each gap type.

| Gap type | Threshold | Action |
| --- | --- | --- |
| Edge zeros (start/end) | Any length touching the start or end of the series | Not imputed (temporal non-operation) |
| Internal structural gap | ≥4 consecutive months | Left missing in N2; imputed by N3 if eligible (Supplementary Note 4) |
| District-wide silence | Month within a structural gap in which no operating facility of the district reported | Not imputed; the whole structural gap containing it is left unfilled |
| Short anomalous zero | Run of <4 zero-reporting months, or month with TE = 0 but other recorded values; $P(0) < 0.05$ (negative binomial test) | Linearly interpolated (N2) |
| Justified zero | Run of <4 zero-reporting months, or month with TE = 0 but other recorded values; $P(0) \geq 0.05$ (negative binomial test) | Retained as genuine absence |
